# Environmental Element Mixture, Neurobehavioral Outcomes, and Immune-Related Antibody Pathway in Adolescents living Near the Taranto Industrial area

**DOI:** 10.64898/2026.12.18.26370876

**Authors:** Somaiyeh Azmoun, Freeman C. Lewis, Stefano Renzetti, Daniel Shoieb, Donatella Placidi, Alessandra Patrono, Cristian Guerini, Elena Colicino, Hari Krishnamurthy, Luca Lambertini, Marco Vinceti, Donald R Smith, Roberto G. Lucchini

**Affiliations:** Department of Environmental Health Sciences, Robert Stempel College of Public Health and Social Work, Florida International University, Miami, FL 33199, USA; Gangarosa Department of Environmental Health, Rollins School of Public Health, Emory University, Atlanta, GA 30322, USA; Department of Medicine and Surgery, University of Parma, Parma, 43126, Italy; Department of Medical and Surgical Specialties, Radiological Sciences and Public Health, University of Brescia, Brescia 25123, Italy; Department of Environmental Medicine and Public Health, Icahn School of Medicine at Mount Sinai, New York, NY 10029, USA; Vibrant Sciences LLC., San Carlos, CA 94070, USA; Department of Diabetes, Obesity and Metabolism Institute, Icahn School of Medicine at Mount Sinai, New York, NY 10029, USA; Department of Biomedical, Metabolic and Neural Sciences, University of Modena and Reggio Emilia (UNIMORE), Via Campi 287, Modena 41125, Italy; Department of Epidemiology, Boston University School of Public Health, 715 Albany Street, Boston, MA 02118, USA; Department of Microbiology and Environmental Toxicology, University of California, Santa Cruz, CA 95064, USA

**Keywords:** Exposomics, Element mixtures, Weighted quantile sum regression, Neurodevelopment, Antibody-wide association study, Neuroimmune biomarkers, Adolescents, Environmental health

## Abstract

**Background:** Environmental mixtures of metals and metalloids may affect neurodevelopment, but immune correlates of these associations remain poorly characterized.

**Objectives:** We investigated associations between a blood element mixture and cognitive and social-behavioral outcomes in adolescents and explored immune-related antibody signatures as candidate intermediate biomarkers.

**Methods:** We analyzed 295 adolescents aged 10–14 years living near the industrial area of Taranto, Italy. Whole-blood concentrations of 23 elements were measured by inductively coupled plasma mass spectrometry (ICP-MS), and plasma reactivity against 170 immune-related antigens was quantified using high-throughput antibody microarray. Cognitive performance and social responsiveness were assessed using the Wechsler Intelligence Scale for Children (WISC-IV) and Social Responsiveness Scale (SRS), respectively. Repeated-holdout weighted quantile sum (WQS) regression, antibody-wide association analyses, a meet-in-the-middle framework, and exploratory indirect-effect mediation analyses were integrated to evaluate mixture associations and identify candidate immune-related mechanistic pathways.

**Results:** Higher WQS metal-mixture indices were associated with lower IQ (β = −4.16; 95% CI: −6.21, −2.11), whereas no association was observed with SRS scores (β = 1.64; 95% CI: −0.26, 3.53). Selenium carried the largest weight in the IQ index (24%), followed by tungsten (19%), copper (13%), zinc (11%), manganese (6%), chromium (6%), with bismuth (4.6%) and mercury (4.4%) just above the threshold; all eight exceeded the equal-weight threshold of 1/23. Antibody-wide and meet-in-the-middle analyses identified overlapping exposure-antibody and antibody-outcome associations. Anti-MDA5 (Melanoma Differentiation-Associated Protein 5) reactivity consistently emerged as a candidate pathway mediator of associations with IQ: higher selenium, copper, and aluminum concentrations were associated with lower anti-MDA5 reactivity, which was in turn positively associated with IQ, yielding significant negative indirect effects for all three elements (ACME β = −3.60, −1.20, −0.56 respectively) whereas no antibody met the false discovery rate threshold for SRS. These findings support potential involvement of innate immune dysregulation in metal-associated cognitive effects.

**Conclusions:** A higher blood element mixture index was inversely associated with cognitive performance (IQ) in these adolescents. Anti-MDA5 reactivity emerged as a candidate immune biomarker of pathways linking exposure and cognitive outcomes. Integrating mixture analysis with high-throughput immune profiling provides new insight into potential neuroimmune mechanisms underlying metal-associated neurodevelopmental effects and highlights the value of exposomic–immunomic approaches in environmental health research.

## 1. Introduction

Environmental exposure to metal/metalloids remains a major public health concern, particularly for children and adolescents, whose developing nervous system is highly vulnerable to toxic environmental insults (Butler et al., 2019; Costa et al., 2004; Lucchini et al., 2019; Perlroth & Branco, 2017; Vrijheid et al., 2016). Industrial emissions release complex mixtures in air, dust, soil, water, and food contamination (Azmoun et al., 2025; Ferri et al., 2012, 2015; Geiger & Cooper, 2010; Lucas et al., 2015; Mititelu et al., 2025; Mohammed et al., 2011). Numerous epidemiological studies have linked exposure to manganese (Mn), lead (Pb), arsenic (As), cadmium (Cd), mercury (Hg), and other trace elements with cognitive impairment, behavioral dysfunction, attention deficits, and autism-related traits (Guo et al., 2025; Heng et al., 2022; Rodríguez-Barranco et al., 2013). Selenium (Se), an essential element with a narrow margin between adequate intake and toxicity, has likewise been associated with growth, neurodevelopmental and immune outcomes in children (Batyrova et al., 2025; Stachika et al., 2026). However, the biological mechanisms through which environmental metal mixtures influence neurobehavioral function remain incompletely understood.

Traditionally, environmental epidemiology studies have focused on individual toxicants although real-world exposures occur as mixtures, whose joint effects may not be adequately captured by single-exposure approaches (Andrade et al., 2017; Lister et al., 2011; Spurgeon et al., 2010). Mixture-based analytical methods such as weighted quantile sum (WQS) regression can estimate an overall mixture association while indicating the relative contribution of the individual components (Carrico et al., 2015; Renzetti et al., 2021; Tanner et al., 2019) While several studies have demonstrated associations between metal mixtures and neurodevelopmental outcomes (Rauh & Margolis, 2016; von Stackelberg et al., 2015), the intermediate biological pathways linking exposure to neurobehavioral dysfunction remain incompletely characterized.

Growing evidence suggests that immune dysregulation may play a critical role in environmentally induced neurotoxicity (Bilbo & Schwarz, 2009; Rock & Patisaul, 2018). Neuroimmune signaling pathways contribute to normal brain development, synaptic plasticity, and neuronal communication, whereas aberrant immune activation has been implicated in cognitive, neurodevelopmental and neurodegenerative disorders (Di Marco et al., 2016; Liberman et al., 2019; Streit, 2001; Zengeler & Lukens, 2021; Zhao et al., 2022). Autoantibodies directed against neuronal and glial proteins have been identified in conditions characterized by altered cognition, social behavior, and neurological dysfunction, suggesting that immune-mediated mechanisms may contribute to brain vulnerability following environmental exposures (Cowan & Petri, 2018; Garay & McAllister, 2010; Novellino et al., 2020; Pape et al., 2019; Prüss, 2021). However, few studies have systematically investigated antibody signatures as potential mediator biomarkers of environmental metal-associated neurobehavioral outcomes in adolescent populations (Gagliano et al., 2025).

The city of Taranto, in Southern Italy, hosts one of the largest steel manufacturing complexes in Europe, and our previous studies in this region have documented elevated pollutant exposures and adverse health effects among children and adolescents living near industrial sources (Lucchini et al., 2019; Peli et al., 2020; Renzetti et al., 2021). High-throughput antibody profiling now makes it possible to characterize immune-related biomarkers of environmental exposure (Erdei et al., 2023; Ronsmans et al., 2022), and combining such profiling with meet-in-the-middle and mediation frameworks can identify candidate intermediate pathways rather than exposure–outcome associations alone (Aung et al., 2020; Stolfi et al., 2024; Xie et al., 2025).

We therefore examined associations between a 23-element blood mixture, immune-related antibody profiles, and neurobehavioral outcomes in adolescents residing near the Taranto industrial area. We hypothesized that higher mixture exposure would be associated with poorer cognitive performance and social responsiveness, that element exposures would be associated with distinct antibody signatures, and that specific antibodies would link exposure to neurobehavioral outcomes. To test this, we combined repeated-holdout WQS regression, antibody-wide association analyses, a meet-in-the-middle framework, and exploratory mediation analyses.

We hypothesized that (i) higher mixture exposure would be associated with impaired cognitive performance and poorer social responsiveness, (ii) metal exposures would be associated with distinct immune-related antibody signatures, and (iii) specific antibodies would mediate associations between environmental metal exposures and neurobehavioral outcomes. By integrating exposure assessment, antibody profiling, mixture modeling, and mediation analyses, this study aims to provide novel insight into immune-mediated mechanisms underlying environmentally associated neurobehavioral dysfunction during adolescence.

## 2. Methods

### 2.1 Study Population

This cross-sectional study included adolescents residing in Taranto, Southern Italy (Figure 1). The area has hosted an integrated steel manufacturing complex since 1964 (Lucchini et al., 2019), together with an oil refinery and a cement factory, resulting in decades of emissions from multiple industrial sources. High-temperature steel production releases complex mixtures of airborne pollutants, including toxic metals, particulate matter, nitrogen and sulfur oxides, arsenic-containing compounds, organic pollutants, and naturally occurring radionuclides, which have contaminated the surrounding environment (Amodio et al., 2013).

**Figure 1.**
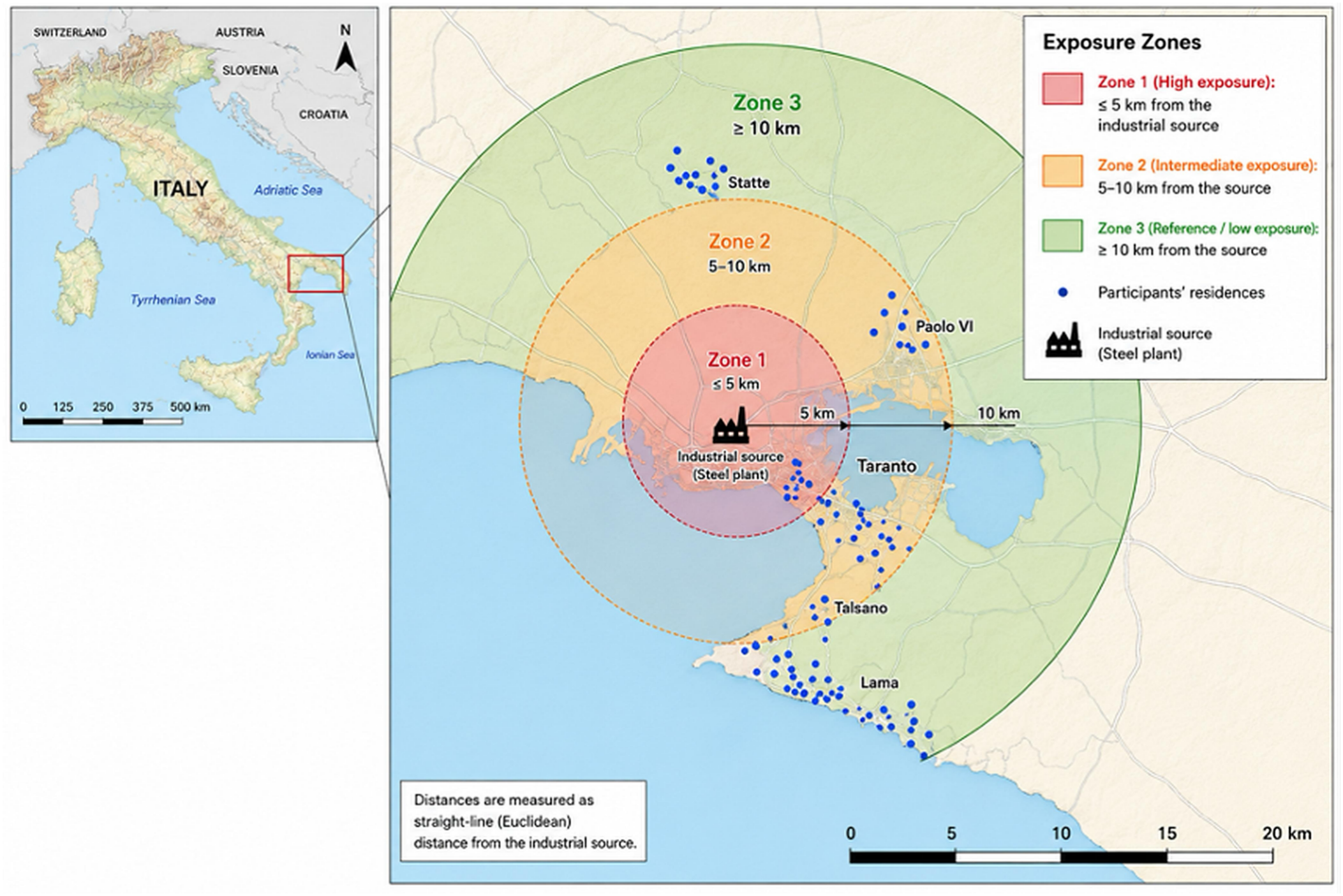
Geographic distribution of study participants and residential exposure zones in Taranto, Italy. The inset map indicates the study area within Italy. Residential locations of participants are shown as blue dots. Zones were defined by Euclidean distance from the integrated steel plant: Zone 1 (high exposure, ≤5 km), Zone 2 (intermediate exposure, >5 to <10 km), or Zone 3 (reference/low exposure, ≥10 km).

Environmental monitoring and biomonitoring studies have consistently documented elevated levels of metals and other industrial pollutants in residents living near the industrial area (Vimercati et al., 2016, 2017). Furthermore, numerous epidemiological investigations have reported increased risks of mortality and morbidity for cancer, respiratory disease, and adverse health outcomes among populations residing in the Taranto area (Pirastu et al., 2014). Children and adolescents represent a population of particular interest because exposure occurs during critical periods of brain development and provides an important opportunity to investigate the biological mechanisms linking chronic metal exposure to neurobehavioral dysfunction (Lucchini et al., 2019).

The study population consisted of 295 adolescents aged 10–14 years who participated in a prior study of our group (Lucchini et al., 2019). Participants were enrolled from 11 middle schools between 2018 and 2019. Recruitment was conducted through school meetings involving parents and teachers, following a protocol approved by the Ethics Committee of the University of Brescia, Italy (protocol number NP 3289). Subsequent laboratory and statistical analyses were approved by the Institutional Review Board of Florida International University, USA (IRB-22-0246; reference 111589). Participants with pre-existing neurological or psychiatric disorders, conditions potentially affecting metal deposition, or dysmetabolic diseases were excluded.

Participants were categorized into three residential exposure zones based on distance from the industrial source: Zone 1 (≤5 km), Zone 2 (>5 to <10 km), and Zone 3 (≥10 km). All participants had resided in their respective study areas since birth. Cognitive and behavioral assessments, blood element measurements, and antibody profiling data were available for analysis; sample sizes varied across outcomes because of missing data.

All participants’ parents or their legal guardians, and adolescents provided written informed assent or consent prior to enrollment. Study procedures were approved by the relevant Institutional Review Boards in Italy and the United States and were conducted in accordance with the principles of the Declaration of Helsinki.

### 2.2 Neurobehavioral Assessments

Neurobehavioral outcomes included full-scale IQ and social responsiveness. Trained neuropsychologists administered assessments individually in quiet rooms at participating schools using standardized protocols with periodic inter-rater calibration. Cognitive function was assessed using the Italian version of the Wechsler Intelligence Scale for Children, Fourth Edition (WISC-IV), which is administered from 6 years to 16 years and 11 months. Social functioning was assessed using the Italian adaptation of the Social Responsiveness Scale (SRS; 4–18 years), completed by parents (Constantino & Gruber, 2005; Zuddas et al., 2010). The SRS evaluates social awareness, communication, social cognition, and autism-related behavioral traits; higher scores indicate poorer social responsiveness and more autism-related traits. Behavioral and emotional functioning were assessed using the Child Behavior Checklist for ages 6–18 (CBCL/6–18), completed by a parent, and the Youth Self-Report for ages 11–18 (YSR/11–18), completed by the adolescent. Because the YSR is administered only from age 11, the 13 participants who were 10 years old at assessment did not complete it, which contributes to the smaller sample size for this instrument. SRS, CBCL and YSR results were analyzed as T-scores; for descriptive analyses, participants were classified according to established clinical cutoffs where appropriate.

### 2.3 Metal Exposure Assessment

Whole-blood samples were collected using trace-element-free collection tubes and stored at 4°C until analysis. For sample preparation, 400 μL of whole blood was diluted with 3.6 mL of ICP-MS diluent containing ultrapure deionized water (18 MΩ), Optima-grade nitric acid, methanol, Triton X-100, and an internal standard mixture. Samples were vortexed thoroughly to ensure complete lysis and homogenization prior to analysis. Whole-blood concentrations were quantified using inductively coupled plasma mass spectrometry (ICP-MS) at Vibrant America Clinical Laboratories (Santa Clara, CA, USA) following validated CLIA-certified laboratory procedures.

Metal quantification was performed using a PerkinElmer NexION ICP-MS system equipped with an ESI SC-4 DX autosampler and operated using Syngistix software (version 4.0). Instrument performance was verified daily through mass calibration, sensitivity optimization, and oxide ratio assessment using certified tuning standards. External multi-point calibration curves were generated using certified reference standards, and analytical accuracy was monitored using commercial quality-control materials. Internal standard correction was applied to compensate for instrumental drift and matrix effects.

The analytical panel included 23 elements relevant to environmental and occupational exposures: aluminum (Al), antimony (Sb), arsenic (As), barium (Ba), beryllium (Be), cadmium (Cd), chromium (Cr), bismuth (Bi), copper (Cu), cesium (Cs), lead (Pb), manganese (Mn), mercury (Hg), gadolinium (Gd), nickel (Ni), selenium (Se), platinum (Pt), tellurium (Te), thallium (Tl), tin (Sn), uranium (U), tungsten (W), and zinc (Zn).

Samples, calibration standards, and quality-control materials were analyzed in duplicate. Only analytical runs meeting predefined acceptance criteria for calibration linearity, instrument stability, and quality-control recovery were included in downstream analyses. Metal concentrations were reviewed under the laboratory’s CLIA-certified workflow and exported for statistical analyses.

Element concentrations were inspected for distributional characteristics and log-transformed when appropriate, for missing data, Values below the LOD were imputed by random draws from a Uniform(0, LOD) distribution; concentrations were log10-transformed for regression analyses and categorized into quartiles for WQS.

### 2.4 Antibody Profiling

Circulating antibody profiles were measured using high-throughput silicon bio-chip protein microarray platforms (Vibrant America LLC, Santa Clara, CA, USA), including the Autoimmune Zoomer and Neural Zoomer panels.

Together, the two panels assessed antibody reactivity against 170 antigens, comprising 106 autoimmune-related targets and 64 neurological-associated antigens. The neurological antigens represented multiple functional categories, including demyelination and myelin proteins, glial and central nervous system injury markers, neurodegeneration– and Alzheimer’s disease-related proteins, neurotransmitters and their receptors, gangliosides, neuromuscular junction proteins, autoimmune encephalitis-associated antigens, and paraneoplastic neuronal antigens.

Purified antigens were immobilized on functionalized silicon bio-chips and assembled into multiplex microarray plates. Diluted plasma samples (1:20) were incubated with the antigen arrays, allowing circulating antibodies to bind their corresponding targets. After washing, bound antibodies were detected using horseradish peroxidase-conjugated anti-human immunoglobulin secondary antibodies and chemiluminescent substrate.

Chemiluminescent signals were captured using a Q-View™ Imager Pro imaging system (Quansys Biosciences, Logan, UT, USA). Antibody reactivity was quantified using the manufacturer’s image analysis workflow with positive, negative, and calibrator controls, and expressed as semi-quantitative signal intensity. Values were log-transformed prior to downstream statistical analyses.

### 2.5 Statistical Analysis

#### 2.5.1 Covariate Selection and Descriptive Analyses

Models were adjusted for age and sex, which were treated as key a priori covariates and were available for nearly all participants. Socioeconomic status (SES) and maternal cognitive status or Standard Progressive Matrices (SPM) were excluded from the primary adjusted models because both variables had substantial missing data, and this missingness was concentrated in Zone 1, the area closest to the industrial source. Adjusting for SES and SPM would therefore have required dropping a disproportionate share of participants from the highest-exposure zone, which risked two problems at once: selection bias (the remaining Zone 1 sample would no longer represent the true exposure group) and reduced statistical power (fewer participants overall). To keep the exposure groups comparable and avoid bias from this uneven missingness, the primary models adjusted only for age and sex.

Participant characteristics were summarized as means ± standard deviations for continuous variables and as frequencies and percentages for categorical variables. Differences across exposure zones were tested using one-way analysis of variance (ANOVA) for continuous characteristics and neurobehavioral scores, chi-square tests for categorical variables, and Kruskal–Wallis tests for element concentrations, whose distributions were skewed. Zone differences in IQ and SRS were additionally estimated using analysis of covariance (ANCOVA) adjusted for age and sex, with Zone 3 as the reference category. All tests were two-sided.

Pairwise associations among element concentrations were assessed using Spearman rank correlation coefficients, and elements were ordered by hierarchical clustering (average linkage on 1 − r) for display.

#### 2.5.2 Antibody–Neurobehavioral Association Analyses

Associations between plasma antibody reactivity and neurobehavioral outcomes were evaluated using multivariable linear regression models adjusted for age and sex. To account for multiple comparisons, the Benjamini–Hochberg procedure was used to control the false discovery rate (FDR) across the antibody panel. Antibodies meeting the predefined FDR significance threshold were considered significant and retained for downstream analyses.

#### 2.5.3 Metal–Antibody Association Analyses

Associations between individual blood element concentrations and antibody reactivity were examined using multivariable linear regression models adjusted for age and sex. Results were visualized using volcano plots to identify significant exposure–immune associations.

#### 2.5.4 Weighted Quantile Sum (WQS) Regression

Repeated-holdout WQS regression was used to estimate joint associations of the 23-element mixture with the neuropsychological scores. Blood metal concentrations were categorized into quartiles (*q* = 4). Directionally constrained models were fitted using 500 bootstrap samples and 100 repeated holdouts with a 40% training and 60% validation split. Models were adjusted for age and sex. Elements with weights greater than the equal-weight threshold of 1/23 (0.043) were considered relative contributors influential to the overall mixture effect. Effect estimates are reported with 95% confidence intervals across repeated holdouts. In sensitivity analyses, we refitted the WQS models with a penalization term on the weights (λ = 100, 1,000 and 10,000, based on the order of magnitude of the AIC of the unpenalized models; Renzetti, Gennings, et al., 2023), and fitted single-element linear regression models adjusted for age and sex, with each element coded as a quartile score (0–3) and as a z-score (Renzetti et al., 2023).

#### 2.5.5 Meet-in-the-Middle Analysis

A meet-in-the-middle analytical framework was applied to identify candidate immune-related biomarkers linking environmental exposure to neurobehavioral outcomes. Candidate antibodies were defined as those significantly associated with both the metal–antibody and antibody–outcome regression analyses at a false discovery rate (FDR) threshold of 0.2, consistent with thresholds previously applied in high-dimensional omics-based meet-in-the-middle analyses to balance the risk of missed discoveries against false discoveries. Because the same dataset was used for both discovery and downstream evaluation, this two-step selection approach may be susceptible to selection bias and overfitting; accordingly, candidate biomarkers identified through this framework were treated as hypothesis-generating and carried forward for exploratory mediation analyses.

#### 2.5.6 Mediation Analysis

Exploratory indirect-effect mediation analyses evaluated whether candidate immune-related antibodies, identified through the meet-in-the-middle framework, mediated associations between individual elements and neurobehavioral outcomes. Average causal mediation effects (ACME), average direct effects (ADE), total effects, and the proportion mediated were estimated using nonparametric bootstrap procedures with 1,000 bootstrap samples (percentile CIs) to account for uncertainty in the indirect effects. Given the exploratory nature of candidate selection, mediation results were interpreted as hypothesis-generating rather than confirmatory, and independent replication in external cohorts is recommended before candidate antibodies can be considered validated mediators.

#### 2.5.7 Software

All statistical analyses were performed using R (version 4.5.2; R Foundation for Statistical Computing, Vienna, Austria) within the RStudio environment (version 2024.12.1+563). WQS regression models were fitted using the gWQS package (version 3.0.5; Renzetti, Curtin, et al., 2023). Antibody-wide association analyses and bootstrap mediation analyses were performed using custom R code based on linear regression models

## 3. Results

### 3.1 Participant Characteristics and Neurobehavioral Outcomes

The adolescent cohort included 295 participants aged 10–14 years living in three residential zones around the Taranto industrial area: Zone 1 (≤5 km from the industrial source) included 38 participants, Zone 2 (>5 to <10 km) included 163 participants, and Zone 3 (≥10 km) included 94 participants. The cohort comprised 128 males and 167 females (Table 1).

**Table 1.**
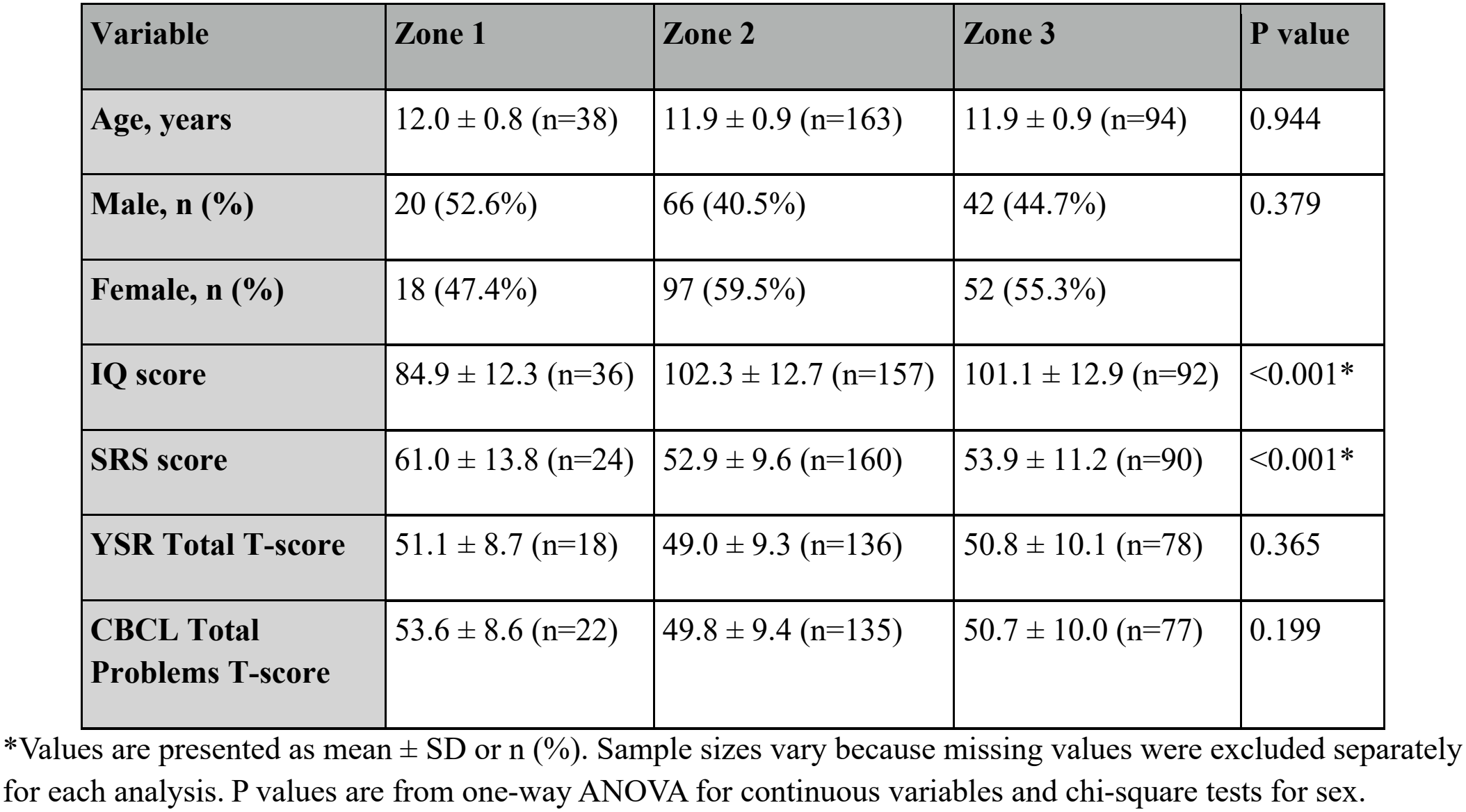
Demographic characteristics and neurobehavioral outcomes of adolescents from the Taranto cohort stratified by residential exposure zone. *Values are presented as mean ± SD or n (%). Sample sizes vary because missing values were excluded separately for each analysis. P values are from one-way ANOVA for continuous variables and chi-square tests for sex.

Whole-blood concentrations of the 23 elements, overall and by residential zone, are presented in Table 2. Concentrations of most elements were higher in Zone 1 than in Zones 2 and 3, and many elements were strongly intercorrelated (Spearman r from −0.32 to 0.93; Figure S1).

**Table 2.** Whole-blood concentrations (μg/L) of the 23 elements in the study population overall (n = 295) and by residential zone.

| **Element** | **Median (IQR)** | **P5–P95** | **Zone 1 (n = 38)** | **Zone 2 (n = 163)** | **Zone 3 (n = 94)** | **P value** |
|---|---|---|---|---|---|---|
| Aluminum (Al) | 23.38 (12.23–34.66) | 0.30–77.89 | 32.16 (30.08–34.43) | 21.55 (0.77–34.93) | 21.89 (15.19–34.21) | 0.002 |
| Antimony (Sb) | 2.14 (0.73–4.47) | 0.02–10.33 | 1.87 (1.78–2.22) | 1.36 (0.05–5.19) | 3.11 (1.61–4.51) | 0.009 |
| Arsenic (As) | 26.63 (10.45–40.48) | 0.20–55.08 | 42.03 (36.88–47.28) | 15.45 (2.15–40.33) | 27.28 (15.38–36.97) | <0.001 |
| Barium (Ba) | 3.37 (0.66–8.50) | 0.01–16.09 | 3.14 (2.22–4.01) | 2.25 (0.04–7.49) | 6.19 (2.36–9.46) | <0.001 |
| Beryllium (Be) | 2.26 (0.22–5.15) | 0.01–11.41 | 2.47 (1.80–3.83) | 0.71 (0.02–5.26) | 3.27 (1.26–5.63) | <0.001 |
| Bismuth (Bi) | 0.05 (0.00–0.09) | 0.00–0.25 | 0.23 (0.13–0.27) | 0.02 (0.00–0.06) | 0.06 (0.04–0.08) | <0.001 |
| Cadmium (Cd) | 0.20 (0.02–0.55) | 0.00–1.83 | 1.64 (0.95–2.28) | 0.06 (0.00–0.34) | 0.24 (0.07–0.45) | <0.001 |
| Cesium (Cs) | 1.07 (0.28–2.29) | 0.02–7.61 | 6.44 (4.15–8.92) | 0.62 (0.04–1.72) | 1.07 (0.71–1.71) | <0.001 |
| Chromium (Cr) | 0.91 (0.45–1.36) | 0.06–2.60 | 1.07 (0.68–1.33) | 0.81 (0.40–1.34) | 1.12 (0.57–1.52) | 0.060 |
| Copper (Cu) | 783.00 (321.50–925.50) | 162.00–1118.30 | 951.00 (901.25–1045.75) | 781.00 (639.50–877.00) | 331.00 (226.75–908.25) | <0.001 |
| Gadolinium (Gd) | 0.00 (0.00–0.02) | 0.00–0.06 | 0.04 (0.02–0.09) | 0.00 (0.00–0.01) | 0.01 (0.00–0.01) | <0.001 |
| Lead (Pb) | 5.87 (1.09–16.50) | 0.04–32.07 | 4.77 (3.37–6.89) | 3.36 (0.11–15.35) | 12.95 (3.76–20.63) | <0.001 |
| Manganese (Mn) | 8.34 (7.20–9.66) | 4.58–13.15 | 8.54 (7.29–10.23) | 7.99 (6.68–9.28) | 8.80 (7.84–9.85) | 0.003 |
| Mercury (Hg) | 0.27 (0.00–1.35) | 0.00–3.58 | 1.91 (0.81–3.24) | 0.01 (0.00–0.71) | 0.51 (0.00–1.18) | <0.001 |
| Nickel (Ni) | 2.34 (0.03–4.76) | 0.01–9.68 | 4.38 (3.83–5.04) | 0.31 (0.02–4.87) | 2.59 (0.35–3.97) | <0.001 |
| Platinum (Pt) | 0.03 (0.00–0.09) | 0.00–0.23 | 0.08 (0.00–0.23) | 0.01 (0.00–0.08) | 0.04 (0.01–0.07) | <0.001 |
| Selenium (Se) | 41.93 (36.22–48.22) | 31.75–64.86 | 59.67 (55.58–67.32) | 42.23 (37.49–46.33) | 36.40 (33.86–42.37) | <0.001 |
| Tellurium (Te) | 0.02 (0.00–0.05) | 0.00–0.12 | 0.03 (0.00–0.05) | 0.02 (0.00–0.04) | 0.03 (0.00–0.05) | 0.286 |
| Thallium (Tl) | 0.06 (0.02–0.15) | 0.00–0.31 | 0.09 (0.06–0.12) | 0.04 (0.00–0.18) | 0.07 (0.03–0.16) | 0.034 |
| Tin (Sn) | 2.05 (0.34–3.93) | 0.00–11.25 | 10.20 (8.19–11.67) | 0.87 (0.01–3.11) | 2.30 (1.34–3.16) | <0.001 |
| Tungsten (W) | 0.11 (0.02–0.28) | 0.00–0.75 | 0.44 (0.29–0.75) | 0.06 (0.00–0.19) | 0.16 (0.05–0.26) | <0.001 |
| Uranium (U) | 0.02 (0.00–0.04) | 0.00–0.07 | 0.01 (0.00–0.03) | 0.01 (0.00–0.04) | 0.02 (0.01–0.04) | 0.010 |
| Zinc (Zn) | 8690.00 (7833.50–9586.50) | 7278.90–11231.60 | 9741.00 (8459.00–10592.00) | 8695.00 (7887.00–9541.00) | 8337.29 (7723.50–9105.75) | <0.001 |

*Values are median (interquartile range); P5–P95, 5th–95th percentiles. P values are from Kruskal–Wallis tests comparing the three zones. Values below the limit of detection (LOD) were imputed by random draws from a Uniform(0, LOD) distribution. Zone 1, ≤5 km; Zone 2, >5 to <10 km; Zone 3, ≥10 km from the industrial source. Pairwise correlations among elements are shown in Figure S1.*

As shown in Figure 2A, age– and sex-adjusted IQ scores, estimated by ANCOVA with Zone 3 as reference, were significantly lower in Zone 1 than in Zone 3 (β = −16.06, 95% CI: −21.00, −11.12; p < 0.001), representing the largest difference observed across zone comparisons, approximately a 16-point deficit in IQ. IQ scores did not differ significantly between Zone 2 and Zone 3 (β = 1.17, 95% CI: −2.12, 4.47; p = 0.48), suggesting that the adverse association with cognitive performance was specific to the highest-exposure zone (Zone 1) rather than reflecting a graded exposure–response pattern across all zones.

**Figure 2.**
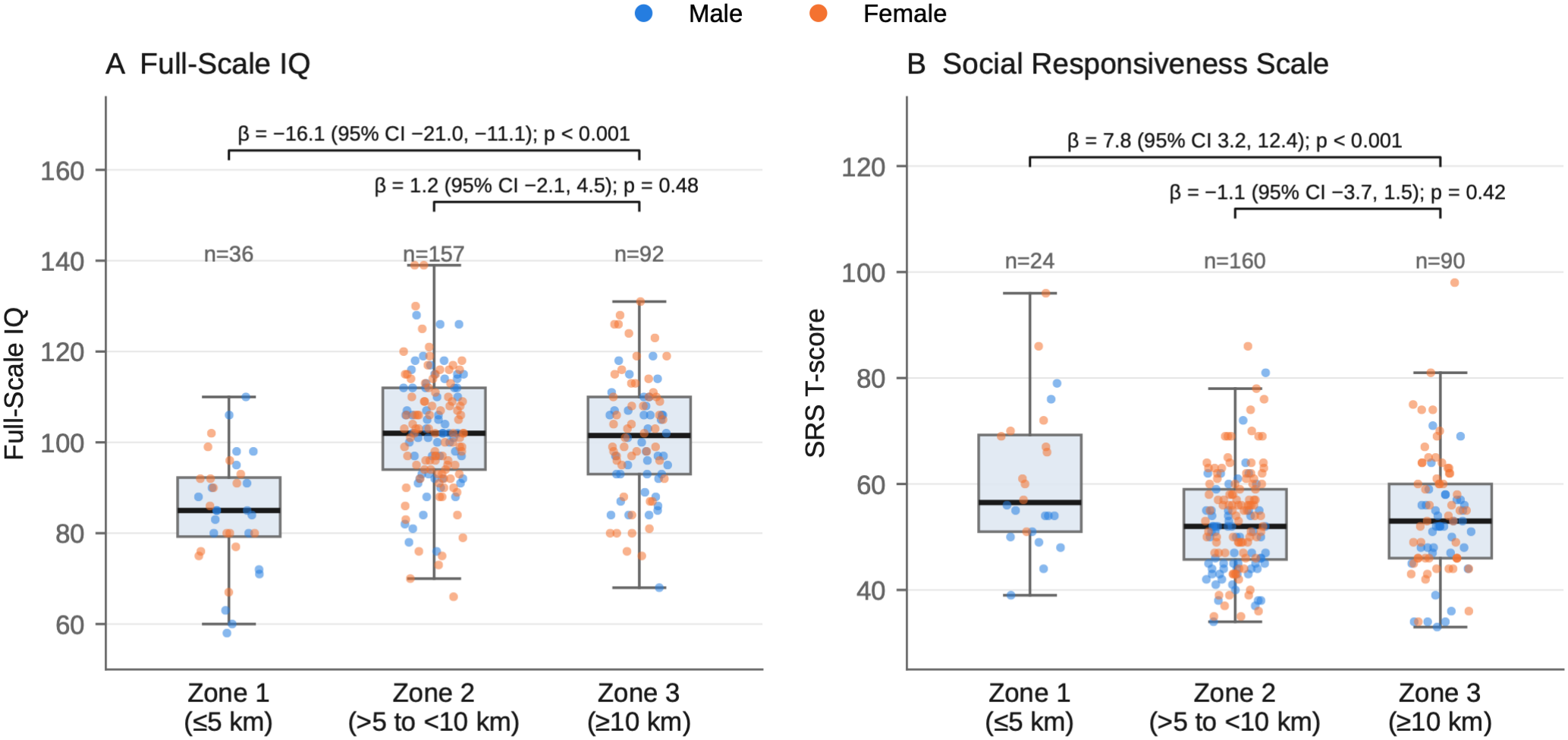
Neurobehavioral Outcomes Across Residential Zones in the Taranto Adolescent Cohort. (A) Full-Scale IQ and (B) SRS T-scores by residential exposure zone. Boxes represent the interquartile range, center lines indicate medians, whiskers extend to 1.5 × IQR, and points represent individual participants, colored by sex. Brackets show age– and sex-adjusted differences relative to Zone 3 (β, 95% CI and p-value), estimated by ANCOVA.

Similarly, SRS scores were significantly higher in Zone 1 than in Zone 3 (β = 7.80, 95% CI: 3.22, 12.37; p < 0.001), indicating poorer social responsiveness in the highest-exposure zone, Figure 2B. As with IQ, SRS scores did not differ significantly between Zone 2 and Zone 3 (β = −1.08, 95% CI: −3.70, 1.54; p = 0.42), again pointing to a zone-specific rather than continuously graded exposure-related pattern in social-behavioral functioning.

In contrast, YSR and CBCL total problem scores did not differ across exposure zones, although these descriptive comparisons were based on smaller and varying sample sizes (Table 1).

### 3.2 Metal Mixture Effects on Neurobehavioral Outcomes

The negative-direction WQS model revealed a significant inverse association between the metal mixture and cognitive performance (Figure 3A). A one-unit increase in the WQS index was associated with a 4.16-point decrease in IQ score (β = −4.16, 95% CI: −6.21 to −2.11).

**Figure 3.**
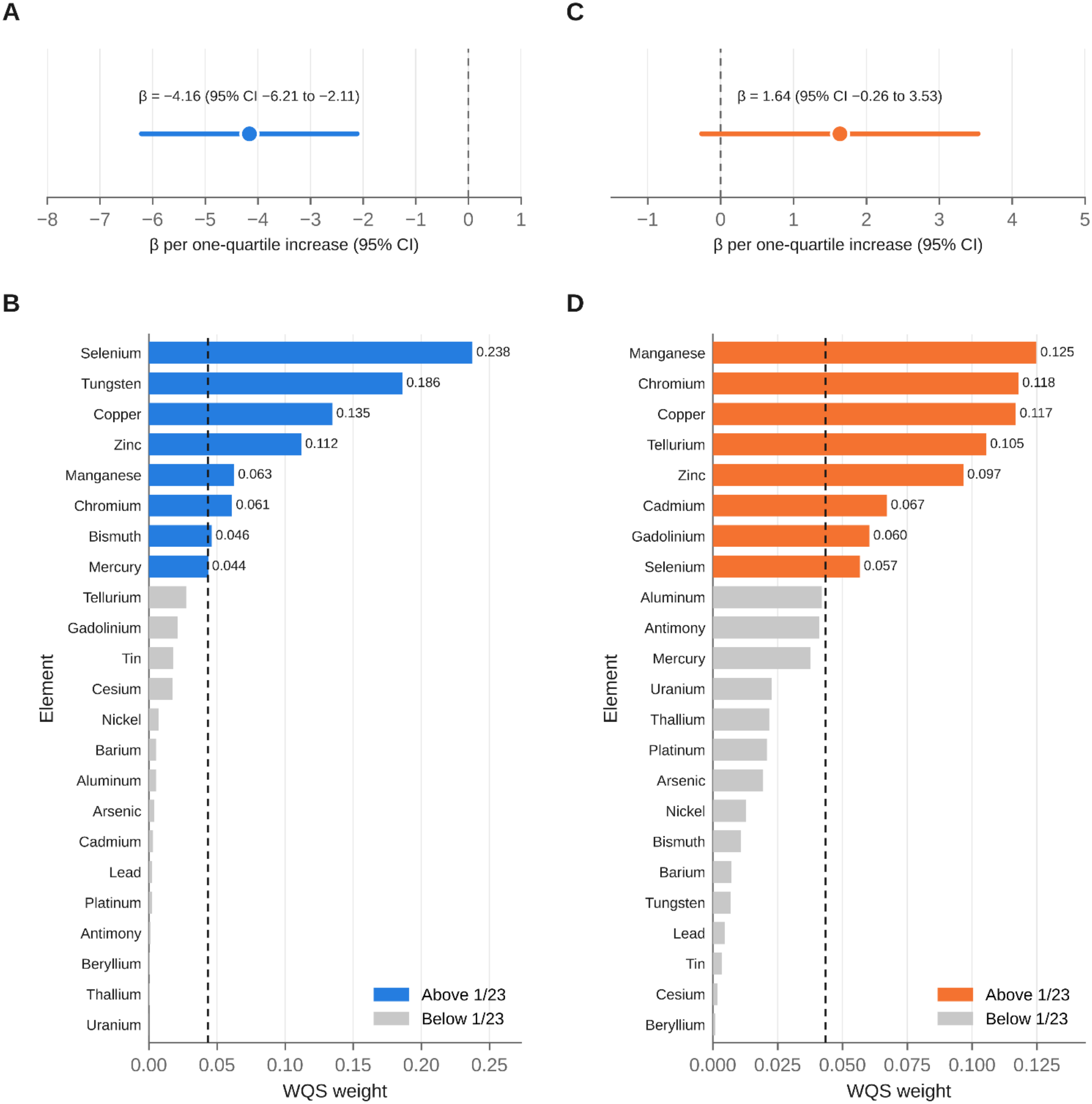
Repeated-holdout WQS regression of the 23-element blood mixture with IQ and social responsiveness. (A) Change in IQ per one-quartile increase in the negative-direction WQS index (β, 95% CI). (B) Element weights in the IQ index. (C) Change in SRS T-score per one-quartile increase in the positive-direction WQS index. (D) Element weights in the SRS index; because the index was not associated with SRS, these weights are shown for completeness and are not interpreted. Dashed lines indicate β = 0 (A, C) and the equal-weight threshold 1/23 = 0.043 (B, D). Models used q = 4, 500 bootstrap samples and 100 repeated holdouts (40% training, 60% validation), and were adjusted for age and sex.

Selenium was the strongest contributor of the IQ index (24%), followed by tungsten (19%), copper (13%), zinc (11%), manganese (6%), and chromium (6%), with bismuth (4.6%) and mercury (4.4%) just above the threshold. These eight elements exceeded the expected uniform weight threshold of 1/23 (0.043) (Figure 3B); weights for all four WQS models are provided in Table S1. This association was robust in sensitivity analyses: the estimate changed little with penalization (β = −3.91 at the highest penalty; Figure S2), and selenium, copper, tungsten and zinc were the only elements inversely associated with IQ in quartile-coded single-element models, Table S2. These four elements remained inversely associated with IQ when modeled as z-scores, together with cesium, cadmium, tin, bismuth and gadolinium, Figure S3(z-score single-element models).

For social responsiveness, the positive-direction WQS index was not associated with SRS scores (β = 1.64, 95% CI: −0.26 to 3.53) (Figure 3C). In the negative-direction model, the validated estimate was positive (β = 2.47, 95% CI: 0.83 to 4.10), opposite in sign to the direction imposed during training (Figure S4). This indicates that no mixture association with lower SRS scores was supported. None of the 23 elements were associated with SRS in single-element models (Table S2), and these results were unchanged with penalization (Figure S2).

### 3.3 Antibody-Wide Association Analyses (AbWAS) of Elements and Neurobehavioral Outcomes

We conducted AbWAS to identify age and sex adjusted associations of immune-related antibody reactivity with blood element concentrations and of antibody reactivity with neurobehavioral outcomes using linear regression models.

Among the 170 antibodies measured, multiple antibodies were significantly associated with individual element concentrations after adjustment for covariates (P < 0.05 and FDR < 0.20; Figure 4A). The largest number of associations were observed for Cu, Al, Se, As, Pb, Sn, Ba, and W. Both positive and negative associations were observed, indicating element-specific associations with antibody reactivity, Table S3(element-antibody associations).

**Figure 4.**
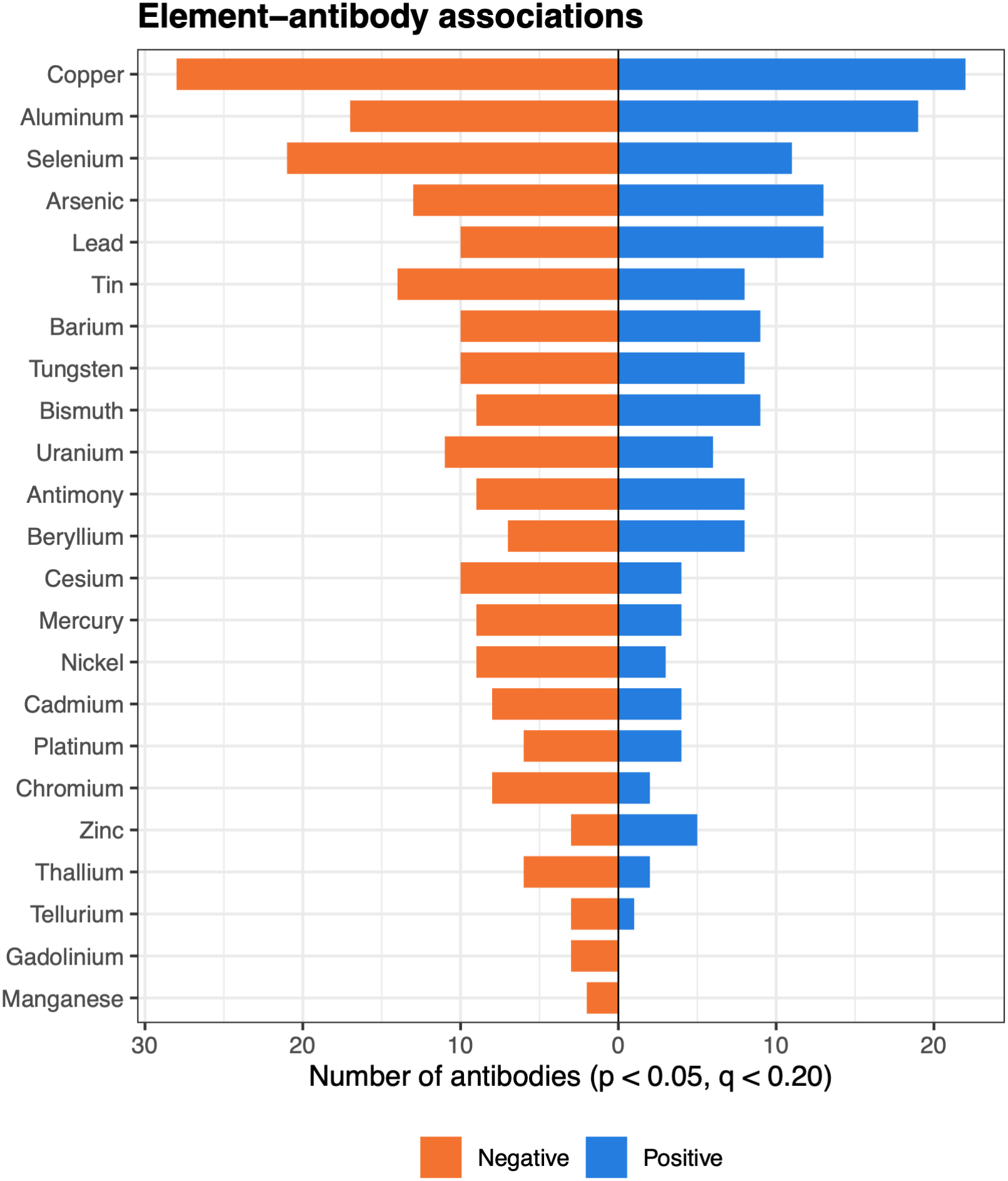
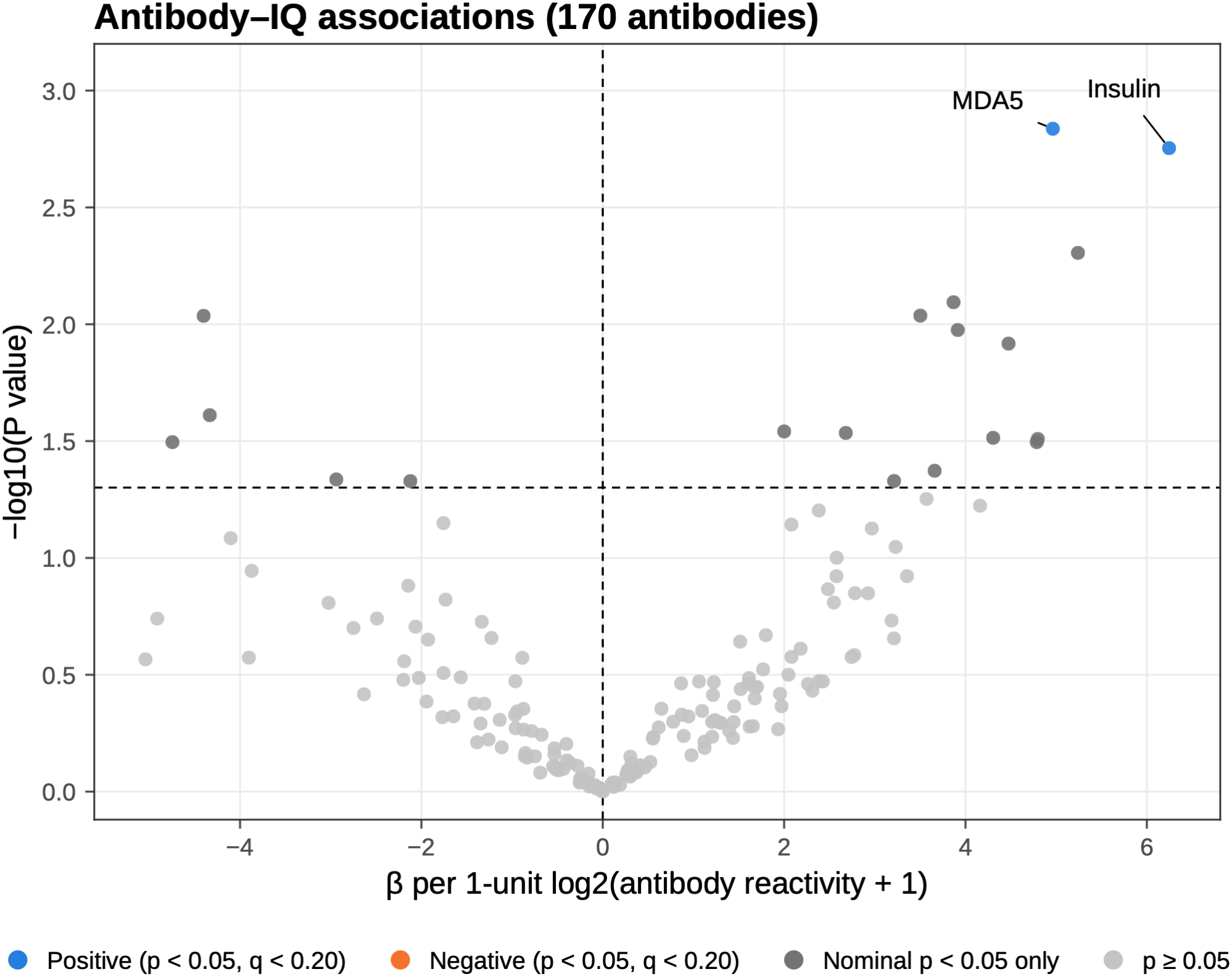
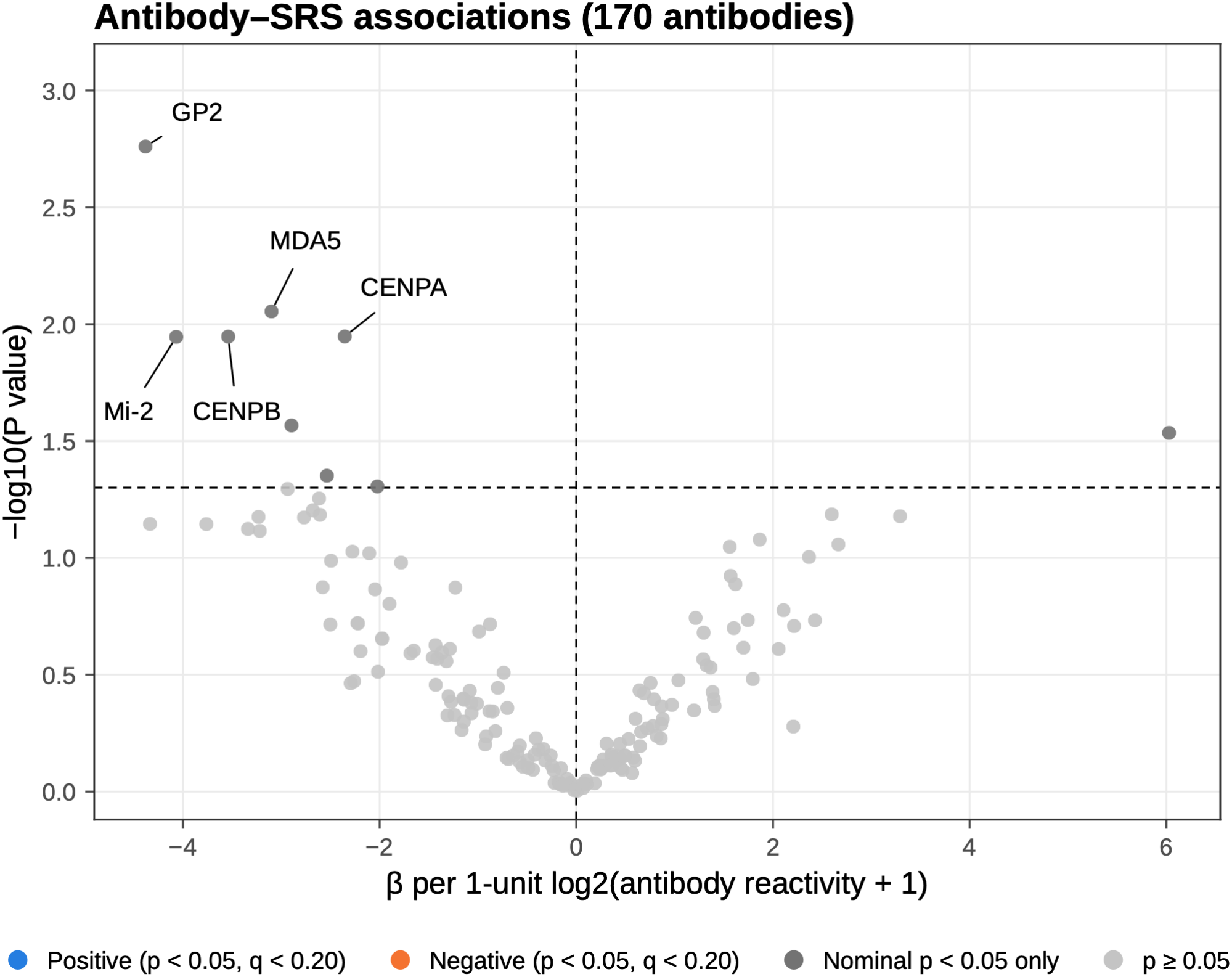
AbWAS of blood elements and neurobehavioral outcomes. (A) Number of circulating immune-related antibodies significantly associated with each of the 23 blood elements (P < 0.05 and FDR q < 0.20); bars to the right indicate positive associations and bars to the left negative associations. (B) Associations between circulating immune-related antibodies and IQ. (C) Associations between circulating immune-related antibodies and SRS scores. Models were adjusted for age and sex, with antibody reactivity log2(x + 1)-transformed and element concentrations log10-transformed. In panels B and C, the x-axis represents the regression coefficient (β) and the y-axis represents −log10(P value). The vertical and horizontal dashed lines indicate β = 0 and P = 0.05, respectively. Blue and orange points indicate positive and negative associations meeting the FDR threshold (q < 0.20); dark grey points indicate nominal associations (P < 0.05, q ≥ 0.20); light grey points indicate non-significant associations (P ≥ 0.05). Antibodies meeting the FDR threshold are annotated; for SRS, where no antibody met the FDR threshold, the antibodies with nominal P < 0.015 are annotated. Element-specific volcano plots are provided in Figure S5.

For IQ, anti-MDA5 (Melanoma Differentiation-Associated Protein 5) and anti-insulin antibody reactivity met the FDR threshold (q < 0.20), both with positive coefficients (Figure 4B, full results in Table S4).

For SRS, no antibody met the FDR threshold (q < 0.20) (Figure 4C). Nominal inverse associations (P < 0.05) were observed for anti-GP2 (Glycoprotein 2), anti-MDA5, anti-CENPA (Centromere Protein A), anti-CENPB (Centromere Protein B), and anti-Mi-2 with higher antibody reactivity associated with lower SRS scores.

### 3.4 Identification of Candidate Antibody Mediators

The MITM analysis identified antibodies that met the exploratory screening criteria in both the element–antibody and antibody–outcome associations.

For IQ, anti-MDA5 emerged as the only overlapping antibody, exhibiting significant associations with multiple elements and positive associations with cognitive performance. Although anti-insulin met the FDR threshold for IQ, it was not significantly associated with any element and was therefore not considered a candidate mediator. For SRS, no antibody met the FDR threshold in the antibody–outcome analysis; therefore, no candidate overlapping antibodies were identified.

### 3.5 Candidate Overlapping Pathways

For IQ, Se (β = −0.92, p = 0.00096), Cu (β = −0.25, p = 0.0078), and Al (β = −0.10, p = 0.010) were inversely associated with anti-MDA5 antibody reactivity. Anti-MDA5 reactivity was positively associated with IQ scores (β = 4.96, p = 0.0015).

### 3.6 Immune-Mediated Indirect Effect Analysis

For IQ, estimated indirect effects through anti-MDA5 reactivity were observed for Se (ACME β = −3.60, p = 0.012), Cu (ACME β = −1.20, p = 0.004) and Al (ACME β = −0.56, p = 0.016) (Figure 5, Table S5). Anti-MDA5 antibody levels were positively associated with IQ scores, indicating that alterations in MDA5 reactivity may partially mediate the relationship between environmental element exposure and cognitive function. For Se, significant direct (ADE β = −26.1, p = 0.002) and total effects (β = −29.7, p < 0.001) remained, suggesting partial rather than complete mediation (approximately 12% of the total effect). For Cu, the total effect was significant (β = −6.18, p = 0.01), while the direct effect was attenuated and no longer significant (ADE β = −4.98, p = 0.054). For Al, the indirect effect was opposite in sign to the non-significant direct and total effects, consistent with inconsistent mediation. These findings support a role for immune-related MDA5 signaling pathways in the association between environmental element exposure and cognitive performance in adolescents.

**Figure 5.**
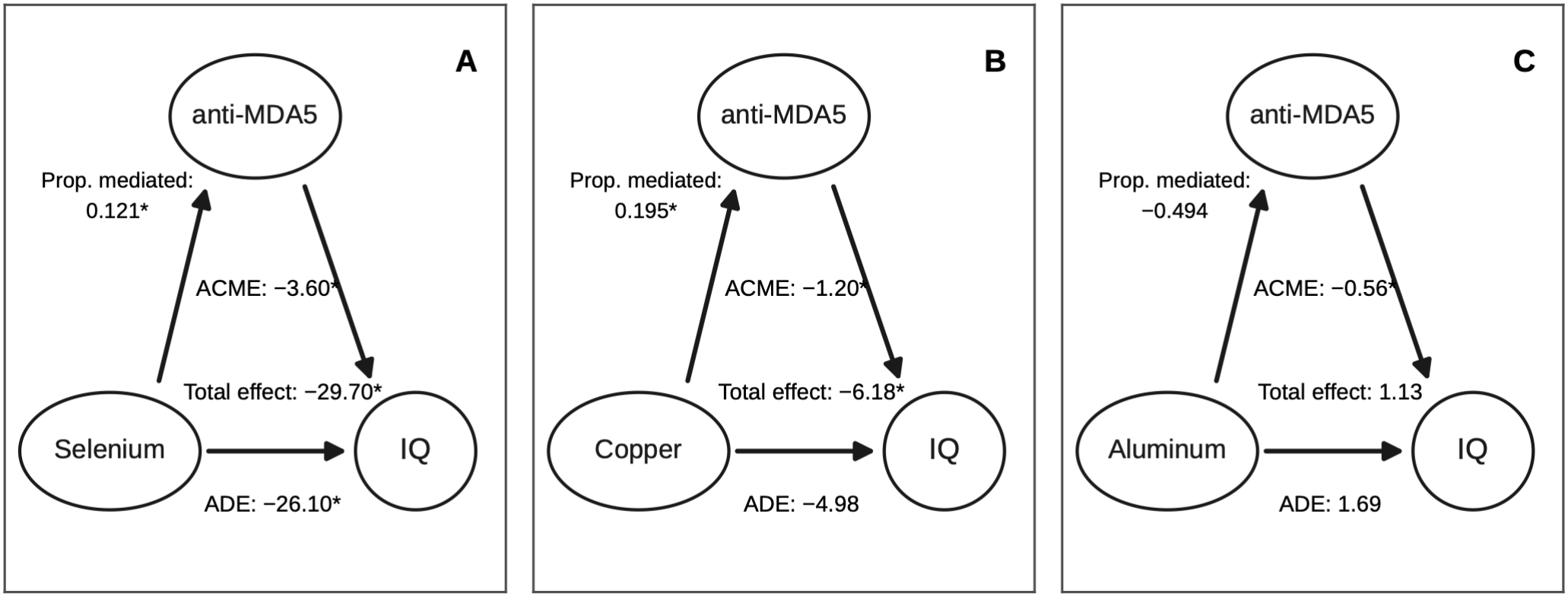
Mediation of the associations between blood elements and IQ by anti-MDA5 reactivity. (A) Selenium, (B) copper and (C) aluminum. Arrows indicate the paths from the element (log10-transformed) to anti-MDA5 reactivity (log2(x + 1)-transformed), from anti-MDA5 reactivity to IQ, and directly from the element to IQ. ACME, average causal mediation (indirect) effect; ADE, average direct effect; Total effect, the sum of the direct and indirect effects; Prop. mediated, the proportion of the total effect mediated by anti-MDA5 reactivity. Effects are expressed as IQ points per 1-unit increase in log10(element). Estimates were obtained from models adjusted for age and sex (n = 285), with percentile confidence intervals and two-sided P values from 1,000 nonparametric bootstrap resamples; full estimates and 95% confidence intervals are reported in Table S5. *P < 0.05. For aluminum the indirect effect was opposite in sign to a non-significant total effect, consistent with inconsistent mediation, so the proportion mediated is not interpretable.

## 4. Discussion

In this study, we integrated blood-element measurements, immune-related antibody profiling, neurobehavioral assessments, mixture modeling, and exploratory indirect-effect mediation analyses in adolescents residing near the large Taranto industrial area. Our results showed, first, adolescents residing closer to the industrial area exhibited significantly lower IQ scores and higher SRS scores, indicating poorer cognitive performance and social responsiveness. Second, the 23-element WQS index was associated with reduced IQ, whereas no consistent association was observed with SRS score**s**. Se, W, Cu, Zn, Mn, and Cr carried the largest weights in the IQ model. Third, antibody-wide association analyses further identified anti-MDA5 reactivity as a candidate immune biomarker shared across environmental element exposures and IQ, with significant indirect effects of Se, Cu, and Al through anti-MDA5.

Our findings are consistent with previous studies reporting inverse associations between element mixtures and cognitive performance in children and adolescents and additionally point to immune-related pathways as a possible contributor. The estimated 4.16-point lower IQ per one-unit increase in the WQS index is quite relevant in scale.

Increasing evidence suggests that immune dysregulation and neuroinflammation may represent important intermediate pathways of developmental neurotoxicants (Bilbo & Schwarz, 2012; Rock & Patisaul, 2018). The developing brain is particularly vulnerable to environmental insults because immune signaling pathways play critical roles in neuronal maturation, synaptic plasticity, and circuit formation. Disruption of these processes during sensitive developmental windows may contribute to long-term alterations in cognition and behavior (Bilbo & Schwarz, 2012; Ronsmans et al., 2022).

Anti-MDA5 reactivity was the most consistent immune correlate across IQ and SRS analyses. MDA5, encoded by IFIH1 (interferon induced with helicase C domain 1) gene, is a cytosolic pattern-recognition receptor that senses double-stranded RNA and activates MAVS-dependent type I interferon, NF-κB, and pro-inflammatory signaling pathways (Brisse & Ly, 2019; Reikine et al., 2014). Although the assay quantified circulating autoantibodies against MDA5 rather than MDA5 expression or activation directly, altered antibody reactivity may reflect dysregulation of innate immune pathways involving this receptor. Because MDA5 signaling is tightly regulated, excessive or persistent activation can promote chronic inflammation and immune-mediated tissue injury. Recent advances have expanded the role of MDA5 beyond antiviral defense. Emerging evidence demonstrates that MDA5 can be activated by endogenous double-stranded RNAs generated during cellular stress, including mitochondrial dysfunction and defective RNA metabolism, thereby initiating sterile inflammatory responses in the absence of viral infection (Dias Junior et al., 2019; Hur, 2019).

In a landmark study, Dhir et al. (2018) demonstrated that disruption of mitochondrial RNA surveillance results in the accumulation and cytosolic release of mitochondrial double-stranded RNAs (mt-dsRNAs), which are recognized by MDA5 and trigger type I interferon signaling independently of viral infection. This discovery established mitochondrial stress as an endogenous activator of innate immune responses and provided a mechanistic link between mitochondrial dysfunction and chronic inflammation. Environmental elements can induce oxidative stress and mitochondrial dysfunction, and our findings suggest that metal-induced cellular stress may contribute to MDA5-related immune dysregulation. Of note, higher Se, Cu, and Al concentrations were associated with lower anti-MDA5 reactivity, and lower reactivity was associated with lower IQ; anti-MDA5 reactivity may therefore reflect altered regulation of MDA5-related innate immune pathways rather than MDA5 activation per se. Notably, selenium, copper, and aluminum exhibited significant indirect effects through anti-MDA5, accounting for a modest proportion of the total effect (approximately 12% for Se), supporting innate immune dysregulation as a biologically plausible mechanistic hypothesis linking environmental exposure to outcomes.

For SRS, no antibody met the FDR threshold, so these findings are exploratory. Anti-GP2 showed the strongest nominal inverse association with SRS and was inversely associated with Cd, Ni and Bi. GP2 is expressed on intestinal microfold (M) cells, where it regulates antigen sampling and host–microbiota interactions, and altered anti-GP2 reactivity has been linked to inflammatory bowel disease (Zhang et al., 2024). Given evidence that disruption of the microbiota–gut–brain axis contributes to neurodevelopmental and behavioral disorders (Dash et al., 2022; Hsiao et al., 2013; Petra et al., 2015; Wang et al., 2023), and that early-life chemical exposure is associated with childhood intestinal inflammation (Midya et al., 2026), mucosal immune pathways merit examination in future studies. Nominal inverse associations with SRS were also observed for CENPA, CENPB, Mi-2 and MDA5; these findings, together with the associations of Cd and Ni with anti-GP2, require replication in larger, independent samples.

Repeated holdout WQS regression demonstrated that the overall blood metal mixture was significantly associated with lower cognitive performance, and this association was robust in penalized WQS models and consistent with single-element analyses, whereas no consistent association was observed for social responsiveness, emphasizing the importance of considering cumulative mixture effects when evaluating environmental metal exposures.

Se received the largest weight in the IQ model, while W, Cu, Zn, Cr, Mn also contributed to the observed mixture effect. These findings support the concept that environmental exposures occur as complex mixtures and highlight the limitations of single-metal approaches (von Stackelberg et al., 2015). Our findings are consistent with previous evidence from our studies in northern Italy, where Bauer et al. reported that joint exposure to Mn, Pb, Cu, and Cr among adolescents living near ferroalloy industries was associated with lower cognitive performance, particularly verbal IQ. Together with the present findings from Taranto in southern Italy, these observations suggest that exposure to complex metal mixtures may adversely influence neurodevelopment across geographically distinct industrially impacted populations in Italy (Bauer et al., 2020a). The absence of a consistent mixture association with SRS may indicate that social-behavioral outcomes are less sensitive to the measured blood-element mixture in this population, or that larger samples are needed to detect such effects. Our findings are supported by a recent environmental investigation by Bilo et al. (2026) conducted in the same Taranto industrial area, which documented widespread soil contamination with multiple potentially toxic elements, including Cu, Pb, Se, and Zn, exhibiting clear spatial gradients with the highest concentrations observed near the steel plant. These environmental data reinforce the plausibility that industrial emissions contribute to the metal mixtures associated with lower cognitive performance observed in our adolescent cohort.

In the present study, Se emerged as the predominant contributor to the adverse metal mixture associated with lower IQ, and its association was consistent across penalized WQS and single-element models, consistent with previous evidence indicating that elevated selenium exposure may exert neurotoxic effects (Amorós et al., 2018; Vinceti et al., 2014). Se, like Mn, is an essential trace element characterized by a remarkably narrow range between physiological requirement and toxicity (Mora et al., 2015) and the neurobehavioral relation may be nonlinear. A directionally constrained WQS model cannot characterize U-shaped associations like those linking Se or Mn to neurobehavior. Therefore, future analyses should examine dose–response shape and evaluate whether Se results persist after accounting for diet, supplement use, and correlated mixture components.

The WQS weights reflect the relative contribution of each metal to the mixture index rather than independent metal-specific effects (Carrico et al., 2015). Thus, the higher weights of Cu, Zn, Mn, and Cr likely reflect both their biological relevance and their co-occurrence within the mixture. This is particularly important for essential elements such as Cu, Zn, and Mn, which have essential biological roles and potentially nonlinear exposure–response relations. In all these cases, the neurodevelopmental effects depend on maintaining physiological homeostasis and may vary according to dose and interactions with other metals (Balachandran et al., 2020; Bauer et al., 2020b; Merced-Nieves et al., 2021).

Strengths include the simultaneous assessment of 23 blood elements and antibody reactivity against 170 immune-related antigens including autoimmune and neuronal targets; use of repeated-holdout WQS regression; integration of exposure, immune, and neurobehavioral data; and study of adolescents living in a well-characterized industrial area during a sensitive developmental period. Integrating antibody-wide association analyses with meet-in-the-middle analysis, and mediation modeling allowed us to examine both mixture effects and potential biological pathways beyond conventional exposure–outcome associations. To our knowledge, this study is among the first to use this integrated approach to investigate immune-related mechanisms linking metal mixtures with cognitive and social-behavioral outcomes in adolescents living in a steel-impacted area.

Several limitations should also be considered. The cross-sectional design and single-time-point measurements preclude causal inference and limit assessment of temporal relationships among metal exposures, antibody responses, and neurobehavioral outcomes. Whole-blood concentrations reflect element-specific exposure windows and may also be influenced by physiology or other disease processes. The relatively modest and outcome-specific sample size, the high-dimensional screening, FDR threshold of q < 0.20, and same-sample selection of candidate pathways increase the possibility of false-positive findings and overfitting. Residual confounding is also likely, particularly by parental cognitive ability, home stimulation, diet, supplement use, pubertal development, and other unmeasured co-exposure to persistent organic pollutants that are known components of steel emissions. Models were not adjusted for residential distance, because distance is more likely an exposure determinant than a confounder, and such adjustment could constitute overadjustment. WQS regression assumes directional homogeneity and is not designed to identify nonlinear or independent component effects, an important limitation for essential elements. Antibody reactivity was semiquantitative and did not establish target-protein expression, immune activation, pathogenic autoimmunity, or tissue-specific effects. Future longitudinal studies incorporating repeated measurements and dose-response analyses are needed to validate these findings and establish causal pathways.

In conclusion, adolescents living closest to the Taranto industrial area (Zone 1) showed lower IQ and poorer social responsiveness than those living farthest away (Zone 3), and a 23-element blood mixture was associated with lower IQ with selenium, tungsten, copper and zinc carrying the largest weights. Anti-MDA5 reactivity identified across multiple analytical approaches suggests that innate immune dysregulation may represent a relevant underlying mechanism linking environmental metal exposure to neurobehavioral dysfunction. Although the identified circulating autoantibodies are more likely to reflect exposure-related immune dysregulation than direct mediators of disease, they may serve as valuable biomarkers of environmental neuroimmune perturbation. By integrating antibody-wide association analysis, repeated-holdout weighted quantile sum regression, meet-in-the-middle analysis, and mediation modeling, this study advances understanding of the complex interactions among environmental exposures, immune responses, and neurodevelopment. Future longitudinal and mechanistic studies are needed to validate these findings and determine the functional roles of the identified immune pathways in exposure-related neurodevelopmental outcomes.

## Data Availability

The participant-level data underlying this study are not publicly available due to participant privacy and ethics restrictions.

## Acknowledgments

The study presented herein was co-funded by the University of Brescia and Regione Puglia [UNBSCLE 9015], the Italian Ministry of Health [CCM 2013 “Biomonitoring and toxicity of pollutants in the territory of Taranto, Italy”]. It was also partially funded by the U.S. National Institute of Environmental Health Sciences (NIH/NIEHS) [R01ES019222, R56ES019222] [T32ES033955]. The authors would like to acknowledge the support from the Florida International University College of Public Health. We are especially grateful to all the children, adolescents and their families, the teachers and public schools of Taranto for their participation and support to this study.

