## Supplementary material for "Environmental Element Mixture, Neurobehavioral Outcomes, and Immune-Related Antibody Pathway in Adolescents living Near the Taranto Industrial area": SA et al_Supplementary Materials.pdf


*Somaiyeh Azmoun et al.*


### Contents



**Figure S1.** Spearman correlations among the 23 blood elements.

**Table S1.** Element weights for the four repeated-holdout WQS indices.

**Figure S2.** Sensitivity analysis: penalized WQS regression.

**Table S2.** Single-element regression models for IQ and SRS (quartile and z-score coding).

**Figure S3.** Single-element associations with IQ and SRS (z-score coding).

**Figure S4.** Repeated-holdout WQS indices in both directions for IQ and SRS.

**Table S3.** Element–antibody associations, 3,910 models (separate Excel file).

**Table S4.** Antibody–outcome associations, 170 antibodies × IQ and SRS (separate Excel file).

**Figure S5.** Element-specific volcano plots of element–antibody associations.

**Table S5.** Bootstrap mediation estimates for element → anti-MDA5 → IQ pathways.

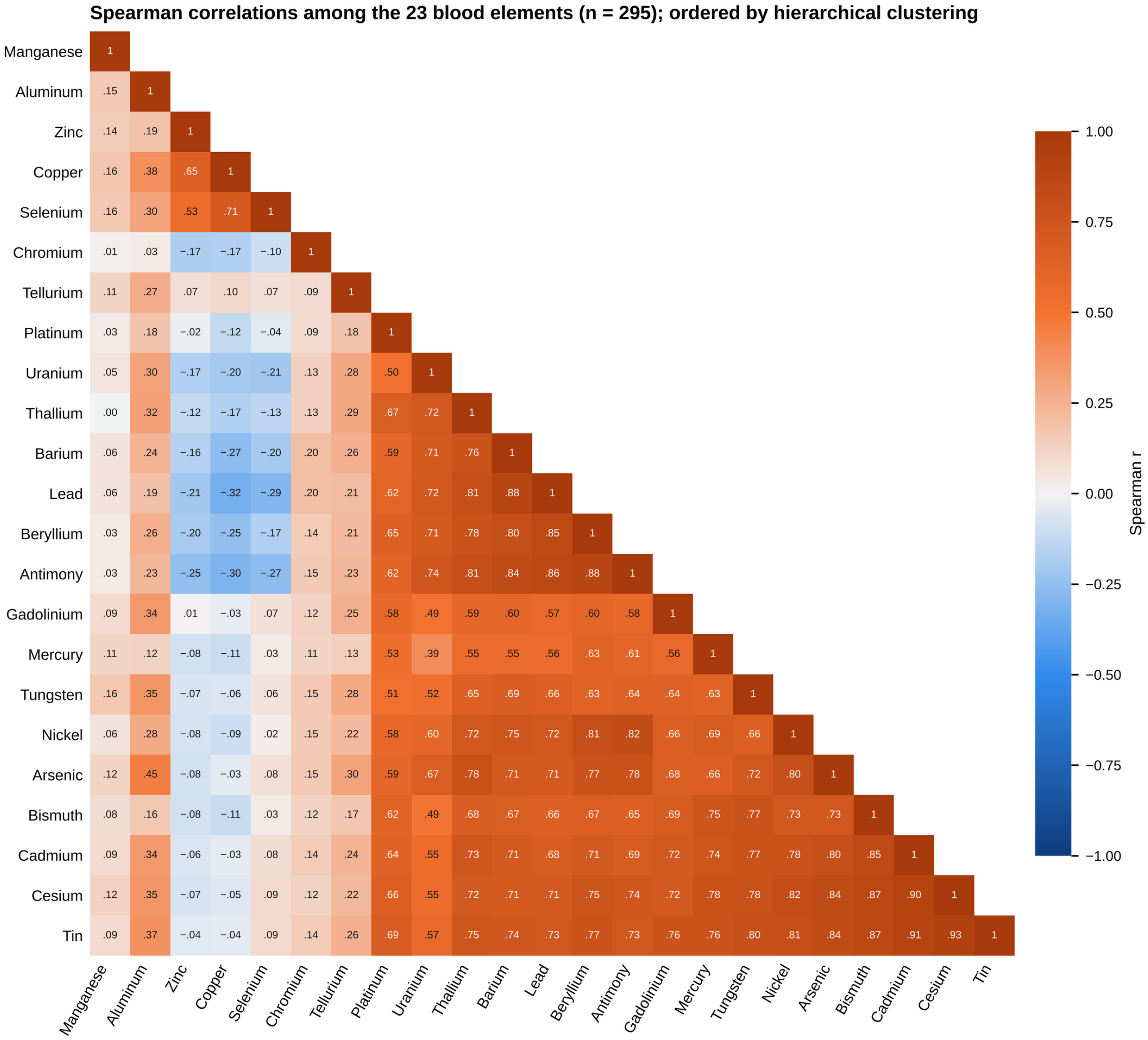


**Figure S1.** Spearman correlation matrix of the 23 whole-blood elements (n = 295). Elements are ordered by hierarchical clustering (average linkage on $1 - r$).

**Table S1.** Element weights for the four repeated-holdout WQS indices (mean weight and 95% CI across repeated holdouts).

| | **IQ** | | **SRS** | |
|---|---|---|---|---|
| **Element** | **Negative direction** | **Positive direction** | **Negative direction** | **Positive direction** |
| Selenium | **0.237 (0.030–0.483)** | 0.008 (0.000–0.061) | **0.158 (0.005–0.480)** | **0.057 (0.002–0.201)** |
| Tungsten | **0.186 (0.015–0.386)** | 0.000 (0.000–0.001) | **0.078 (0.000–0.398)** | 0.007 (0.000–0.042) |
| Copper | **0.135 (0.021–0.294)** | 0.007 (0.000–0.033) | 0.033 (0.000–0.167) | **0.117 (0.015–0.276)** |
| Zinc | **0.112 (0.004–0.418)** | **0.044 (0.000–0.176)** | **0.108 (0.001–0.426)** | **0.097 (0.006–0.280)** |
| Manganese | **0.063 (0.004–0.195)** | **0.064 (0.001–0.244)** | **0.052 (0.000–0.234)** | **0.125 (0.023–0.280)** |
| Chromium | **0.061 (0.004–0.152)** | **0.075 (0.003–0.269)** | **0.097 (0.003–0.371)** | **0.118 (0.012–0.307)** |
| Bismuth | **0.046 (0.004–0.185)** | 0.001 (0.000–0.006) | **0.050 (0.000–0.192)** | 0.011 (0.000–0.071) |
| Mercury | **0.043 (0.001–0.181)** | 0.009 (0.000–0.067) | **0.046 (0.000–0.265)** | 0.038 (0.001–0.150) |
| Tellurium | 0.027 (0.000–0.129) | **0.099 (0.001–0.372)** | 0.040 (0.001–0.205) | **0.105 (0.011–0.287)** |
| Gadolinium | 0.021 (0.000–0.087) | 0.005 (0.000–0.032) | 0.009 (0.000–0.057) | **0.060 (0.001–0.180)** |
| Tin | 0.018 (0.000–0.126) | 0.000 (0.000–0.002) | 0.010 (0.000–0.060) | 0.004 (0.000–0.026) |
| Cesium | 0.018 (0.000–0.110) | 0.002 (0.000–0.019) | 0.022 (0.000–0.107) | 0.002 (0.000–0.009) |
| Nickel | 0.007 (0.000–0.042) | 0.002 (0.000–0.014) | 0.009 (0.000–0.088) | 0.013 (0.000–0.068) |
| Barium | 0.005 (0.000–0.026) | 0.010 (0.000–0.066) | 0.028 (0.000–0.157) | 0.007 (0.000–0.037) |
| Aluminum | 0.005 (0.000–0.032) | **0.054 (0.001–0.178)** | 0.037 (0.000–0.220) | 0.042 (0.001–0.176) |
| Arsenic | 0.004 (0.000–0.023) | 0.003 (0.000–0.027) | 0.006 (0.000–0.046) | 0.019 (0.000–0.112) |
| Cadmium | 0.003 (0.000–0.017) | 0.002 (0.000–0.020) | 0.001 (0.000–0.003) | **0.067 (0.002–0.194)** |
| Lead | 0.002 (0.000–0.018) | 0.041 (0.000–0.178) | 0.042 (0.000–0.173) | 0.005 (0.000–0.031) |
| Platinum | 0.002 (0.000–0.012) | **0.074 (0.001–0.273)** | 0.026 (0.000–0.146) | 0.021 (0.000–0.088) |
| Antimony | 0.001 (0.000–0.007) | **0.066 (0.003–0.216)** | 0.009 (0.000–0.063) | 0.041 (0.001–0.185) |
| Beryllium | 0.001 (0.000–0.007) | 0.029 (0.000–0.188) | **0.073 (0.000–0.303)** | 0.001 (0.000–0.009) |
| Thallium | 0.001 (0.000–0.004) | 0.032 (0.000–0.135) | 0.008 (0.000–0.046) | 0.022 (0.000–0.090) |
| Uranium | 0.000 (0.000–0.001) | **0.372 (0.065–0.699)** | **0.060 (0.000–0.222)** | 0.023 (0.000–0.126) |

*Bold, weight above the equal-weight threshold 1/23 (0.043). Elements are ordered by weight in the IQ negative-direction index. Only the IQ negative-direction index was associated with the outcome (Figure 3; Figure S4); weights for the other indices are shown for completeness and should not be interpreted. Models used* $q = 4$*, 500 bootstrap samples and 100 repeated holdouts (40% training, 60% validation), adjusted for age and sex.*

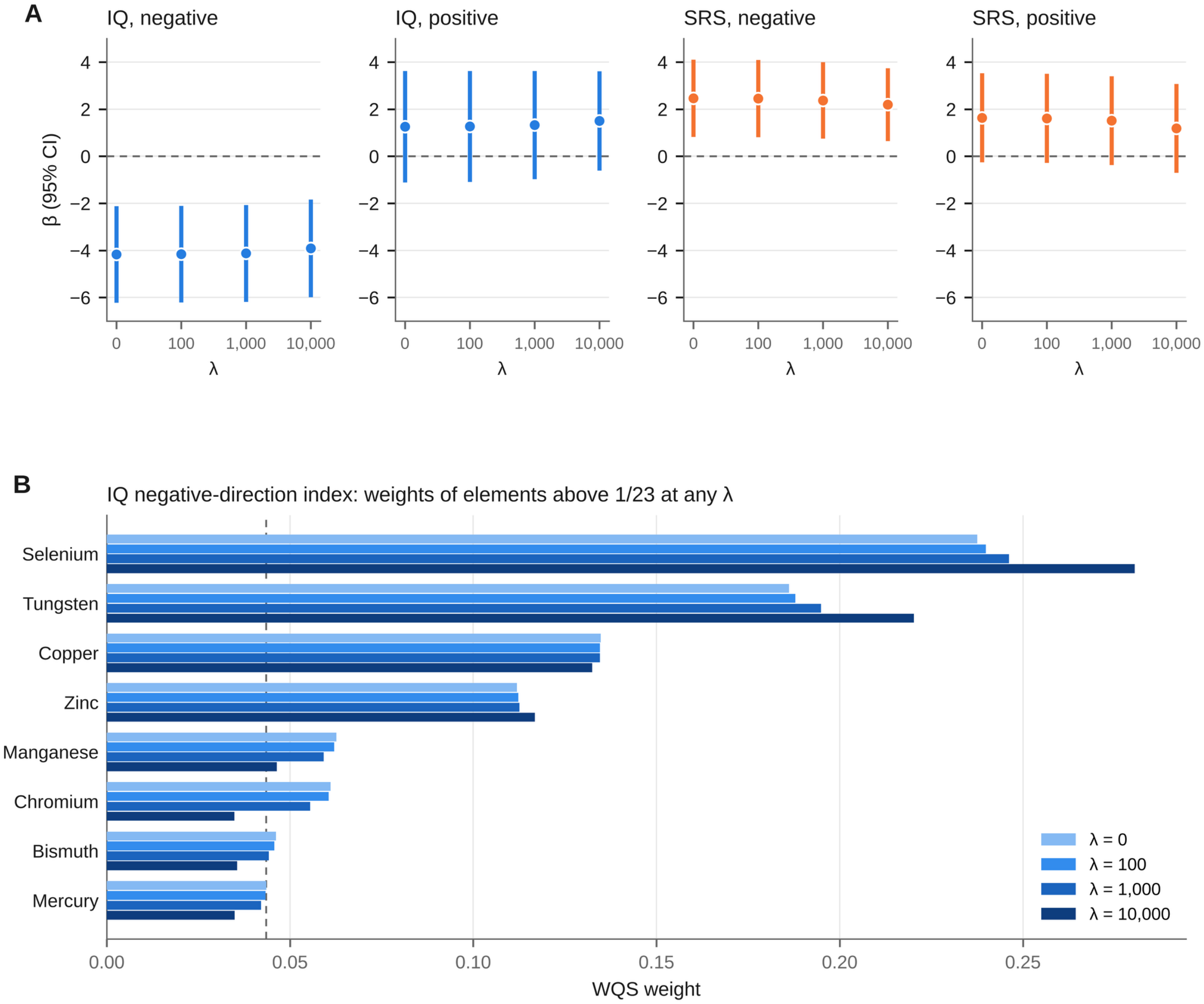


**Figure S2.** Sensitivity analysis with penalized WQS regression. (A) $\beta$ (95% CI) per one-quartile increase in each WQS index for penalty values $\lambda = 0$ (unpenalized), 100, 1,000 and 10,000, chosen from the order of magnitude of the AIC of the unpenalized models. (B) Weights in the IQ negative-direction index for elements exceeding the equal-weight threshold (dashed line, 1/23) at any $\lambda$. Models were adjusted for age and sex.

**Table S2.** Single-element linear regression models for IQ and SRS, with each element coded as a quartile score (0–3) and as a z-score.

| | **IQ (n = 285)** | | **SRS (n = 274)** | |
|---|---|---|---|---|
| **Element** | **Quartile score, β (95% CI)** | **z-score, β (95% CI)** | **Quartile score, β (95% CI)** | **z-score, β (95% CI)** |
| Aluminum | −0.01 (−1.45, 1.44) | 0.78 (−0.85, 2.41) | 0.61 (−0.50, 1.71) | −0.08 (−1.32, 1.16) |
| Antimony | **1.50 (0.04, 2.95)** | 1.60 (−0.05, 3.25) | 0.59 (−0.53, 1.71) | 0.50 (−0.77, 1.76) |
| Arsenic | −0.35 (−1.80, 1.10) | −0.00 (−1.63, 1.63) | 0.75 (−0.36, 1.85) | 0.80 (−0.44, 2.04) |
| Barium | 0.58 (−0.87, 2.03) | 0.22 (−1.41, 1.85) | 0.13 (−0.98, 1.24) | 0.23 (−1.01, 1.47) |
| Beryllium | 0.89 (−0.57, 2.35) | 0.93 (−0.71, 2.56) | −0.07 (−1.18, 1.05) | −0.18 (−1.43, 1.06) |
| Bismuth | −1.23 (−2.70, 0.23) | **−2.54 (−4.16, −0.91)** | 0.26 (−0.86, 1.39) | 0.40 (−0.87, 1.67) |
| Cadmium | −0.72 (−2.19, 0.76) | **−3.16 (−4.74, −1.57)** | 1.05 (−0.07, 2.17) | 1.02 (−0.22, 2.25) |
| Cesium | −0.89 (−2.36, 0.58) | **−3.24 (−4.83, −1.65)** | 0.37 (−0.76, 1.50) | 0.81 (−0.44, 2.06) |
| Chromium | −0.03 (−1.47, 1.42) | 0.18 (−1.45, 1.81) | 0.41 (−0.69, 1.51) | 0.41 (−0.84, 1.65) |
| Copper | **−2.24 (−3.67, −0.81)** | **−1.92 (−3.54, −0.31)** | 0.84 (−0.26, 1.95) | 0.85 (−0.39, 2.09) |
| Gadolinium | −0.81 (−2.26, 0.64) | **−1.93 (−3.55, −0.32)** | 1.04 (−0.07, 2.15) | 0.60 (−0.64, 1.83) |
| Lead | 1.18 (−0.27, 2.63) | 1.01 (−0.61, 2.63) | 0.14 (−0.97, 1.25) | −0.63 (−1.87, 0.61) |
| Manganese | −0.58 (−2.03, 0.86) | −0.61 (−2.23, 1.02) | 0.76 (−0.35, 1.86) | 1.07 (−0.17, 2.31) |
| Mercury | −0.93 (−2.43, 0.57) | −0.38 (−2.03, 1.26) | 0.45 (−0.69, 1.59) | −0.49 (−1.74, 0.77) |
| Nickel | −0.29 (−1.74, 1.16) | 0.65 (−0.99, 2.30) | 0.55 (−0.55, 1.66) | −0.01 (−1.26, 1.24) |
| Platinum | 0.81 (−0.65, 2.27) | −0.66 (−2.29, 0.97) | 0.52 (−0.60, 1.65) | 0.70 (−0.54, 1.95) |
| Selenium | **−2.71 (−4.15, −1.28)** | **−3.56 (−5.13, −1.99)** | 0.39 (−0.74, 1.51) | 0.95 (−0.29, 2.19) |
| Tellurium | 0.44 (−1.01, 1.88) | −0.18 (−1.81, 1.45) | 0.84 (−0.26, 1.94) | 0.55 (−0.69, 1.78) |
| Thallium | 1.11 (−0.34, 2.56) | **1.91 (0.28, 3.54)** | 0.62 (−0.49, 1.74) | 0.43 (−0.82, 1.69) |
| Tin | −1.09 (−2.55, 0.37) | **−3.18 (−4.77, −1.58)** | 0.47 (−0.64, 1.59) | 0.73 (−0.52, 1.98) |
| Tungsten | **−2.13 (−3.57, −0.69)** | **−2.07 (−3.68, −0.46)** | 0.29 (−0.83, 1.41) | 0.22 (−1.02, 1.46) |
| Uranium | **2.27 (0.85, 3.70)** | 1.34 (−0.28, 2.96) | 0.26 (−0.85, 1.37) | 0.40 (−0.84, 1.64) |
| Zinc | **−1.64 (−3.10, −0.18)** | **−2.13 (−3.76, −0.50)** | 0.56 (−0.55, 1.68) | 0.42 (−0.84, 1.68) |

*β is the change in score per one-quartile increase (quartile coding) or per 1-SD increase (z-score coding) in the element, from separate linear models adjusted for age and sex. Bold, 95% CI excludes 0.*

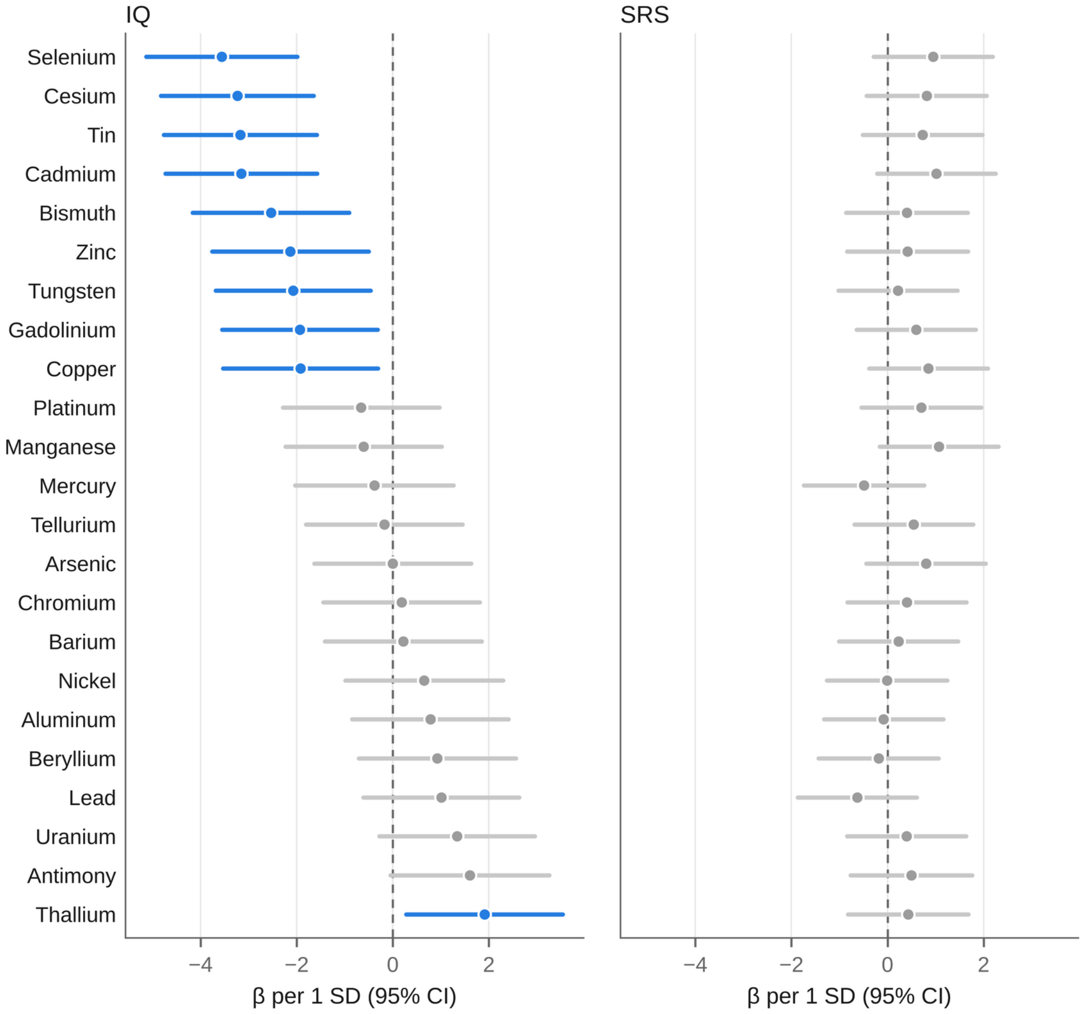


**Figure S3.** Single-element associations with IQ and SRS (z-score coding). Points and bars show $\beta$ (95% CI) per 1-SD increase in each element from separate linear models adjusted for age and sex; blue indicates a 95% CI excluding 0. Elements are ordered by the IQ estimate.

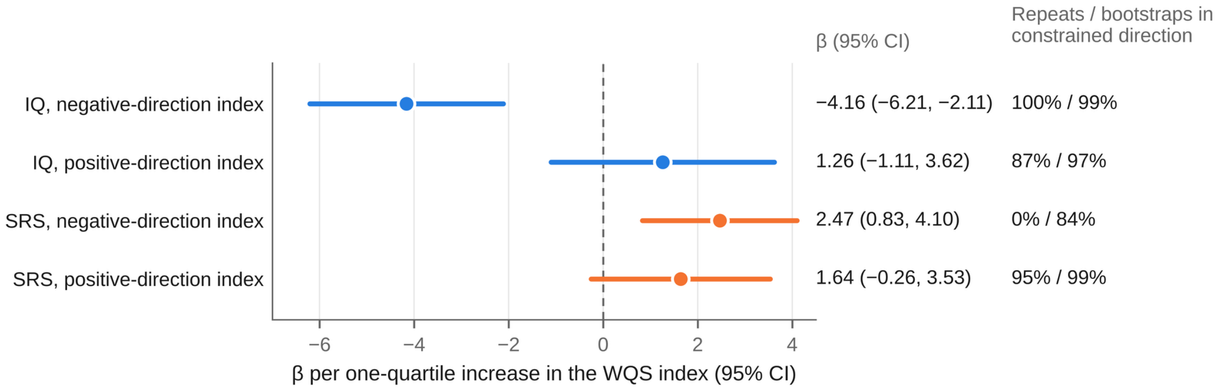


**Figure S4.** Repeated-holdout WQS indices estimated in both directions for IQ and SRS. $\beta$ (95% CI) per one-quartile increase in each index. The right-hand column shows the percentage of repeated holdouts and of bootstrap samples with estimates in the constrained direction. The SRS negative-direction index yielded a positive validated estimate, opposite in sign to the direction imposed during training, indicating no supported mixture association with lower SRS scores.

### Tables S3 and S4

**Table S4.** Associations between blood element concentrations and antibody reactivity for all 3,910 element–antibody pairs (23 elements × 170 antibodies), with $\beta$, SE, 95% CI, P, FDR q and significance flag. Provided as a separate Excel file (Tables_S4_S5_AbWAS_results.xlsx, sheet “Table S4”).

**Table S5.** Associations between antibody reactivity and IQ and SRS for all 170 antibodies, with $\beta$, SE, 95% CI, P, FDR q and significance flag. Provided in the same Excel file (sheet “Table S5”).

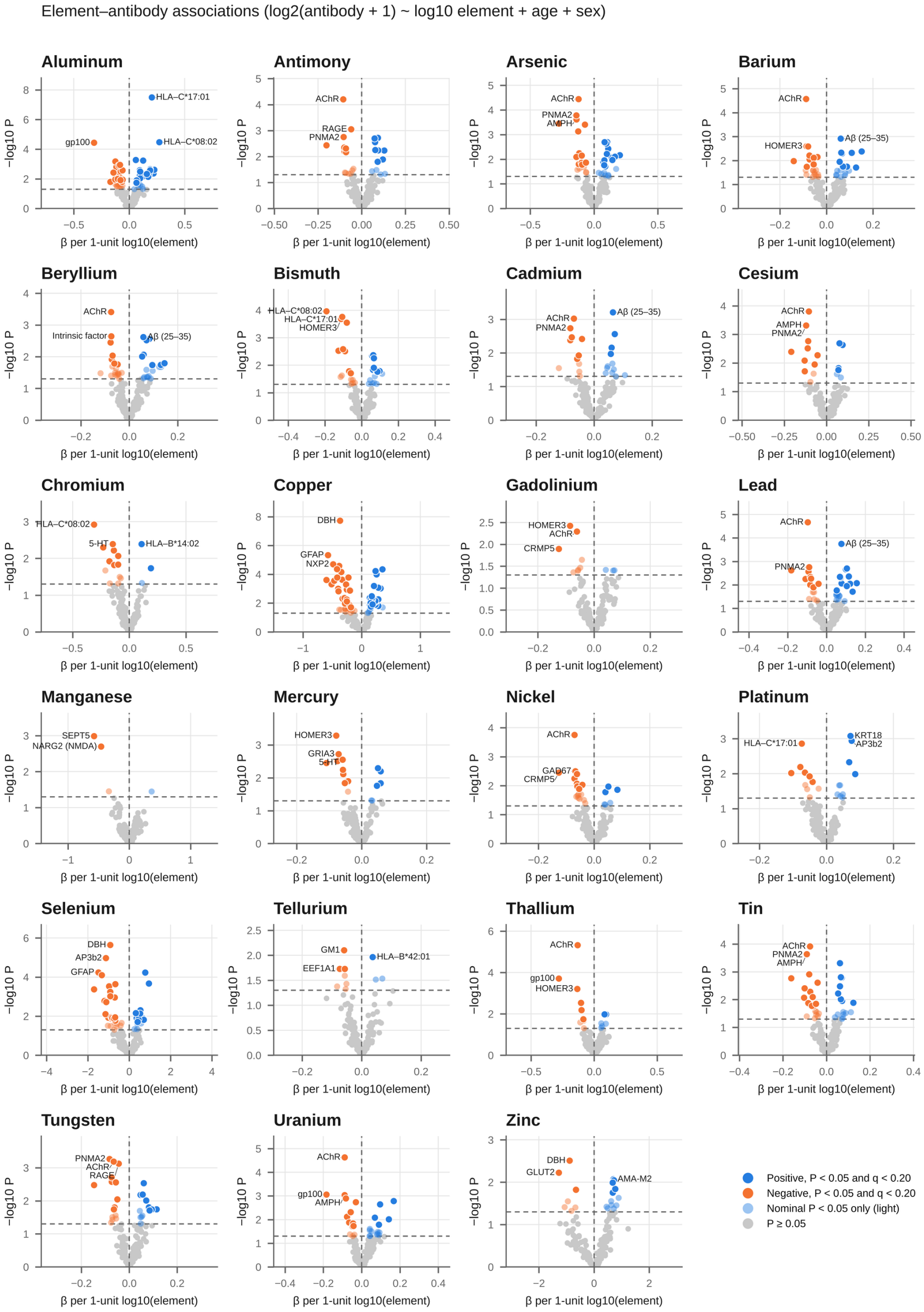


**Figure S5.** Element-specific volcano plots of associations between each of the 23 blood elements (log10-transformed) and the 170 antibodies (log2(x + 1)-transformed), adjusted for age and sex. Dashed lines indicate $\beta = 0$ and $P = 0.05$. Dark blue and orange points indicate positive and negative associations meeting $P < 0.05$ and FDR $q < 0.20$ (BH correction across all 3,910 tests); light points indicate nominal associations ($P < 0.05$, $q \geq 0.20$); grey points indicate $P \geq 0.05$. The three strongest FDR-significant associations per element are labeled. AChR, acetylcholine receptor; Aβ, beta-amyloid; AMA-M2, anti-mitochondrial antibody M2; AMPH, amphiphysin; DBH, dopamine beta-hydroxylase; GAD67, glutamate decarboxylase 67 kDa; GLUT2, glucose transporter 2; GM1, ganglioside GM1; gp100, PMEL/SILV/gp100; 5-HT, serotonin; KRT18, keratin 18.

**Table S5.** Bootstrap mediation estimates for candidate element → anti-MDA5 → IQ pathways.

| Pathway | Effect | Estimate (95% CI) | P value |
| --- | --- | --- | --- |
| Selenium → anti-MDA5 → IQ | ACME (indirect) | −3.60 (−8.93, −0.72) | 0.012 |
| Selenium → anti-MDA5 → IQ | ADE (direct) | −26.10 (−41.04, −12.69) | 0.002 |
| Selenium → anti-MDA5 → IQ | Total effect | −29.70 (−46.28, −16.84) | <0.001 |
| Selenium → anti-MDA5 → IQ | Proportion mediated | 0.12 (0.03, 0.30) | — |
| Copper → anti-MDA5 → IQ | ACME (indirect) | −1.20 (−2.62, −0.25) | 0.004 |
| Copper → anti-MDA5 → IQ | ADE (direct) | −4.98 (−9.16, 0.06) | 0.054 |
| Copper → anti-MDA5 → IQ | Total effect | −6.18 (−10.70, −1.39) | 0.010 |
| Copper → anti-MDA5 → IQ | Proportion mediated | 0.19 (0.04, 0.89) | — |
| Aluminum → anti-MDA5 → IQ | ACME (indirect) | −0.56 (−1.25, −0.07) | 0.016 |
| Aluminum → anti-MDA5 → IQ | ADE (direct) | 1.69 (−0.00, 3.58) | 0.054 |
| Aluminum → anti-MDA5 → IQ | Total effect | 1.13 (−0.66, 2.96) | 0.220 |
| Aluminum → anti-MDA5 → IQ | Proportion mediated | −0.49 (−5.06, 5.70) | — |

*Estimates are per 1-unit increase in log10(element). ACME, average causal mediation (indirect) effect; ADE, average direct effect. 95% CIs are percentile intervals from 1,000 nonparametric bootstrap resamples; P values are two-sided bootstrap P values. Models were adjusted for age and sex (n = 285). For aluminum, the total effect was not significant and opposite in sign to the indirect effect, so the proportion mediated is not interpretable (inconsistent mediation).*
